# Artificial Intelligence Analysis of Routine Echocardiography to Detect Obstructive Coronary Artery Disease: A Multisite Study

**DOI:** 10.64898/2026.12.24.26371435

**Authors:** Xin Dai, John I. Jackson, Jose James, Adarsha Bhattarai, Andrei-Valentin Brincus, Andra Radoi, Maria Tarniceriu, Mathias Lalika, Roxanne Coderre, Demilade Adedinsewo, Chadi Ayoub, Partho Sengupta, Philip Araoz, Ryan Demmer, Barry A. Borlaug, Paul Friedman, Francisco Lopez-Jimenez, Patricia A. Pellikka, Zachi Attia, Garvan Kane, Timothy J. Poterucha

## Abstract

**Background:** Although resting transthoracic echocardiography (TTE) is often a first-line test in the cardiac diagnostic work-up, it is insensitive for detecting coronary artery disease (CAD) without overt regional wall motion abnormalities (RWMA) or reduced left ventricular ejection fraction (LVEF). Advances in artificial intelligence (AI) may enable CAD detection from resting images.

**Objectives:** To determine whether AI analysis of routine resting TTE detects obstructive CAD beyond conventional cardiovascular risk factors and standard echocardiographic findings such as RWMA or reduced LVEF.

**Methods:** We studied adults with TTE within 1 year before coronary computed tomography angiography or invasive coronary angiography. Obstructive CAD was defined as ≥70% stenosis in a major coronary artery or ≥50% left main stenosis. A video AI model analyzing all B-mode clips was developed to detect CAD in 12,231 patients at one site and evaluated in an internal test cohort and at 3 geographically distinct external sites, totaling 16,459 test patients. Performance was compared with a baseline model, a logistic regression incorporating cardiovascular risk factors, LVEF, and RWMA, as well as the PREVENT atherosclerotic cardiovascular disease (ASCVD) risk score.

**Results:** AI-echo detected obstructive CAD with areas under the receiver operating characteristic curve (AUROCs) of 0.85 to 0.88 across the 4 test cohorts, exceeding the baseline model in every cohort (AUROC 0.72–0.77; P<0.001). The AI-echo was superior to the PREVENT score for stratifying CAD risk (PREVENT AUROC 0.65 to 0.70; P<0.001). AI-echo scores increased progressively from normal coronary arteries to obstructive CAD with a complete occlusion (P<0.001 for trend). Performance remained strong even when LVEF was preserved and there were no RWMA, with consistent superiority to the baseline logistic regression model among outpatients across all 4 cohorts (AUROC 0.83–0.87 vs 0.70–0.74).

**Conclusions:** Routine resting echocardiography contains information about underlying coronary disease beyond conventional cardiovascular risk factors, LVEF, and regional wall motion. This signal was reproducible across geographically distinct cohorts, tracked anatomic disease severity, and remained strong when conventional echocardiographic findings were absent. AI-echo may transform a routinely acquired echocardiogram into an opportunity to recognize otherwise unsuspected CAD and potentially optimize therapy.

## INTRODUCTION

Coronary artery disease (CAD) remains a leading cause of death worldwide despite effective therapies.^1,2^ Diagnostic evaluation has historically emphasized flow-limiting stenoses and inducible ischemia, but emphasis has recently shifted toward earlier recognition of CAD itself, including nonobstructive disease, because anatomic disease burden predicts future events and creates opportunities for preventive treatment before infarction occurs.^3,4^ Coronary calcium and coronary computed tomography angiography (CTA) are helpful to characterize disease that has developed, integrating the cumulative effects of risk exposure, susceptibility, treatment, and time rather than relying solely on individual risk factors.^5^

Many patients with CAD undergo transthoracic echocardiography (TTE) as part of their evaluation,^6^ while many others undergo TTE for unrelated indications despite having unrecognized CAD. Resting TTE may conventionally raise suspicion for CAD through findings such as regional wall motion abnormalities (RWMA), which often reflect prior myocardial infarction or severe CAD, or reduced left ventricular ejection fraction (LVEF), which may accompany more extensive ischemic heart disease.^2^ However, in patients with preserved LVEF (>50%) and no RWMA, conventional resting echocardiography provides little reason to suspect CAD despite the possible presence of substantial coronary atherosclerosis.

Prior studies have shown that AI can extract coronary information from echocardiography, including prediction of coronary artery calcium from resting TTE,^7^ angiographically defined CAD in relatively small, selected cohorts,^8^ and severe CAD from stress echocardiography.^9^ Resting echocardiographic radiomics also identified severe CAD in a small pilot cohort.^10^ These studies established proof of concept, but largely targeted a surrogate of atherosclerotic burden, augmented a test designed to provoke ischemia, or lacked large-scale external validation.

Whether a routine resting echocardiogram contains a reproducible signal of anatomically defined coronary stenosis, independent of conventional risk factors, LVEF, and wall motion abnormalities, remains unknown.

In this study, we aimed to (1) develop and evaluate an AI model for detection of anatomically defined obstructive CAD from routine TTE across independent test cohorts, (2) determine whether AI provides information beyond conventional clinical risk factors, LVEF, and RWMA, and (3) examine whether AI-echo scores track the spectrum of anatomic coronary disease severity.

## METHODS

### Study Overview

This retrospective diagnostic study used data from 4 sites of 1 health care system: Mayo Clinic in Rochester, Minnesota; Arizona; Florida; and the Mayo Clinic Health System (MCHS), which is in the upper Midwest. The institutional review board approved the study and waived informed consent (IRB 25-004974). We included only patients with research authorization.

### Study Population

We included adults with a routine, clinically indicated TTE and a coronary reference test consisting of either invasive coronary angiogram or a coronary CTA within 1 year after it. We planned subgroup analyses by the interval from the TTE to the coronary reference test. The coronary reference tests were from 2018 to 2026, and the TTEs from 2017 to 2026. Each coronary reference test was paired with the most recent eligible TTE before it; when a TTE was paired with coronary CTA and invasive angiography, the invasive angiography was the selected coronary reference test to reflect its status as a gold standard assessment of luminal stenosis.

In order to develop a system focused on de novo detection of CAD, we excluded a study with a percutaneous coronary intervention or coronary artery bypass grafting before the coronary reference test, another major cardiac procedure before the TTE, or major congenital heart disease. A percutaneous coronary intervention during the index angiography did not exclude a study. We excluded stress, transesophageal, pediatric, and other nonstandard examinations, and studies with fewer than 30 video clips. Limited TTE studies were used only for training. We kept 1 study per patient: in the development cohort, the study with the earliest coronary reference test, and in each test cohort, the most recent TTE (Supplemental Methods S1, Supplemental Figure S1).

We assigned patients, not studies, to cohorts. A patient with any Rochester study was a Rochester patient, and the studies of that patient at other sites were removed. We divided the Rochester patients into a development cohort and an internal test cohort by a fixed rule on the patient identifier. Patients with studies only at Arizona, Florida, or MCHS formed 3 external cohorts. No patient was in more than 1 cohort.

To standardize anatomic disease severity across coronary CTA and invasive coronary angiography, we applied stenosis thresholds corresponding to the Coronary Artery Disease Reporting and Data System (CAD-RADS) 2.0 framework^11^ and reported the resulting categories using standard clinical coronary disease terminology: normal coronaries, minimal CAD (1–24% diameter stenosis), mild CAD (25–49% stenosis), moderate CAD (50–69% stenosis), obstructive CAD (CAD-RADS 4A or the angiographic equivalent), obstructive CAD with left main or 3-vessel involvement (CAD-RADS 4B or the angiographic equivalent), and obstructive CAD with a complete occlusion (CAD-RADS 5 or the angiographic equivalent of a total occlusion) (Table 1). The primary outcome was obstructive CAD: a diameter stenosis ≥70% in a major coronary artery other than the left main, or ≥50% in the left main coronary artery.^12^ For invasive angiography, the stenosis of each vessel came from the structured catheterization laboratory report. For coronary CTA, 2 large language models (Gemini 3.7 Flash, Google; GPT-5.4 nano, OpenAI) independently extracted the stenosis of each vessel from the clinical report, and we kept a study only when the 2 models gave the same category (Supplemental Methods S2). We excluded a CTA without obstructive CAD in which a major vessel was not evaluable. A random sampling of 100 CTA reports was reviewed by a cardiologist (T.J.P.) to assess the quality of the automated abstraction. Agreement was high, and the few differences reflected uncertainty in the report itself, such as a stenosis described as borderline moderate to severe, or part of the coronary anatomy described as difficult to assess. In the test cohorts, 79.4% to 96.4% of the CTA studies were dedicated coronary CTA. The remainder were CTA obtained for a different indication, such as structural intervention planning or aorta assessment, in which a graded coronary report was included in the radiologist assessment.

**Table 1.** Characteristics of the development and test cohorts.

| **Characteristic** | **Development** | **Internal test** | **Arizona** | **Florida** | **MCHS** |
|---|---|---|---|---|---|
| Studies | 12,231 | 1,323 | 3,133 | 6,189 | 5,814 |
| Patients | 12,231 | 1,323 | 3,133 | 6,189 | 5,814 |
| Obstructive CAD, n (%) | 3,742 (30.6) | 402 (30.4) | 1,123 (35.8) | 1,443 (23.3) | 2,708 (46.6) |
| Age, years, median (IQR) | 67 (58–75) | 67 (57–75) | 68 (59–76) | 65 (57–72) | 69 (60–77) |
| Female sex, n (%) | 5,169 (42.3) | 553 (41.8) | 1,142 (36.5) | 2,694 (43.5) | 2,377 (40.9) |
| Race, n (%) |  |  |  |  |  |
| White | 11,337 (92.7) | 1,237 (93.5) | 2,798 (89.3) | 5,247 (84.8) | 5,626 (96.8) |
| Black or African American | 292 (2.4) | 27 (2.0) | 73 (2.3) | 567 (9.2) | 70 (1.2) |
| Asian | 231 (1.9) | 15 (1.1) | 102 (3.3) | 176 (2.8) | 42 (0.7) |
| American Indian or Alaska Native | 63 (0.5) | 7 (0.5) | 66 (2.1) | 17 (0.3) | 17 (0.3) |
| Native Hawaiian or Other Pacific Islander | 5 (0.0) | 2 (0.2) | 12 (0.4) | 8 (0.1) | 2 (0.0) |
| Other | 117 (1.0) | 10 (0.8) | 31 (1.0) | 42 (0.7) | 17 (0.3) |
| Multiple | 15 (0.1) | 1 (0.1) | 0 (0.0) | 0 (0.0) | 3 (0.1) |
| Unknown | 171 (1.4) | 24 (1.8) | 51 (1.6) | 132 (2.1) | 37 (0.6) |
| Hispanic or Latino, n (%) | 337 (2.8) | 48 (3.6) | 250 (8.0) | 366 (5.9) | 106 (1.8) |
| Ethnicity unknown | 290 (2.4) | 32 (2.4) | 76 (2.4) | 146 (2.4) | 78 (1.3) |
| Hypertension, n (%) | 7,657 (62.6) | 814 (61.5) | 1,959 (62.5) | 3,637 (58.8) | 4,678 (80.5) |
| Diabetes, n (%) | 3,037 (24.8) | 299 (22.6) | 762 (24.3) | 1,682 (27.2) | 2,054 (35.3) |
| Hyperlipidemia, n (%) | 7,359 (60.2) | 798 (60.3) | 1,875 (59.8) | 3,335 (53.9) | 4,647 (79.9) |
| Smoking, n (%) |  |  |  |  |  |
| Never | 6,611 (54.1) | 728 (55.0) | 1,813 (57.9) | 3,399 (54.9) | 2,417 (41.6) |
| Former | 4,629 (37.8) | 508 (38.4) | 1,156 (36.9) | 2,401 (38.8) | 2,644 (45.5) |
| Current | 860 (7.0) | 80 (6.0) | 132 (4.2) | 301 (4.9) | 711 (12.2) |
| Unknown | 131 (1.1) | 7 (0.5) | 32 (1.0) | 88 (1.4) | 42 (0.7) |
| Coronary reference test, n (%) |  |  |  |  |  |
| Coronary CTA | 5,305 (43.4) | 574 (43.4) | 915 (29.2) | 2,541 (41.1) | 605 (10.4) |
| Invasive angiography | 6,926 (56.6) | 749 (56.6) | 2,218 (70.8) | 3,648 (58.9) | 5,209 (89.6) |
| Coronary disease classification,* n (%) |  |  |  |  |  |
| Normal coronaries | 3,137 (25.6) | 326 (24.6) | 817 (26.1) | 1,731 (28.0) | 809 (13.9) |
| Minimal CAD | 1,733 (14.2) | 193 (14.6) | 530 (16.9) | 929 (15.0) | 903 (15.5) |
| Mild CAD | 2,275 (18.6) | 271 (20.5) | 454 (14.5) | 1,321 (21.3) | 827 (14.2) |
| Moderate CAD | 1,344 (11.0) | 131 (9.9) | 209 (6.7) | 765 (12.4) | 567 (9.8) |
| Obstructive CAD | 2,170 (17.7) | 227 (17.2) | 656 (20.9) | 848 (13.7) | 1,468 (25.2) |
| Obstructive CAD with left main or 3-vessel involvement | 600 (4.9) | 67 (5.1) | 139 (4.4) | 238 (3.8) | 452 (7.8) |
| Obstructive CAD with a complete occlusion | 972 (7.9) | 108 (8.2) | 328 (10.5) | 357 (5.8) | 788 (13.6) |
| Setting, n (%) |  |  |  |  |  |
| Outpatient | 8,684 (71.0) | 962 (72.7) | 1,975 (63.0) | 5,014 (81.0) | 2,666 (45.9) |
| ED/inpatient | 3,539 (28.9) | 361 (27.3) | 1,158 (37.0) | 1,175 (19.0) | 3,148 (54.1) |
| **Characteristic** | **Development** | **Internal test** | **Arizona** | **Florida** | **MCHS** |
| LVEF, %, median (IQR) | 60 (53–64) | 60 (54–64) | 60 (53–64) | 62 (57–67) | 57 (45–62) |
| LV phenotype, n (%) |  |  |  |  |  |
| Preserved LVEF, no RWMA | 8,503 (69.5) | 925 (69.9) | 2,179 (69.5) | 5,000 (80.8) | 3,075 (52.9) |
| Preserved LVEF with RWMA | 921 (7.5) | 106 (8.0) | 274 (8.7) | 306 (4.9) | 774 (13.3) |
| Reduced LVEF, global hypokinesis | 953 (7.8) | 94 (7.1) | 256 (8.2) | 346 (5.6) | 724 (12.5) |
| Reduced LVEF with RWMA | 1,387 (11.3) | 153 (11.6) | 371 (11.8) | 384 (6.2) | 1,132 (19.5) |
| Unclassified | 467 (3.8) | 45 (3.4) | 53 (1.7) | 153 (2.5) | 109 (1.9) |
| TTE to coronary reference test, days, median (IQR) | 8 (1–52) | 8 (1–50) | 10 (1–46) | 26 (3–72) | 3 (0–37) |

**Legend.** Values are n (%) or median (interquartile range [IQR]), per study; each cohort includes 1 study per patient. Race and ethnicity are US Office of Management and Budget categories from the patient record. Hypertension, diabetes, and hyperlipidemia: any ICD-10-CM or ICD-9-CM code on or before the TTE. Preserved LVEF: >50%. Reduced LVEF: ≤50%. Global hypokinesis: a global wall motion abnormality without a RWMA. A study with LVEF >50% and no wall motion statement was classified as without RWMA (same rule used in the baseline model; Supplemental Methods S4). Unclassified: no LVEF, no wall motion status with LVEF ≤50%, or a reduced LVEF with neither a RWMA nor global hypokinesis. \*Coronary disease classification by the CAD-RADS 2.0 category of the maximum stenosis:<sup>11</sup> normal coronaries, 0% (CAD-RADS 0); minimal CAD, 1% to 24% (CAD-RADS 1); mild CAD, 25% to 49% (CAD-RADS 2); moderate CAD, 50% to 69% (CAD-RADS 3); obstructive CAD, 70% to 99% (CAD-RADS 4A); obstructive CAD with left main or 3-vessel involvement, a left main stenosis ≥50% or a stenosis ≥70% in each of the 3 major vessels (CAD-RADS 4B); obstructive CAD with a complete occlusion, 100% (CAD-RADS 5). Missing values (age/sex/LVEF/no patient record for race, ethnicity, and risk factors): development 63/65/305/1; internal 5/5/25/0; Arizona 3/3/10/0; Florida 48/48/73/0; MCHS 26/26/41/0. Care setting not recorded: development 8. CAD = coronary artery disease; CAD-RADS = Coronary Artery Disease Reporting and Data System; CTA = computed tomography angiography; ED = emergency department; LVEF = left ventricular ejection fraction; MCHS = Mayo Clinic Health System; RWMA = regional wall motion abnormality; TTE = transthoracic echocardiography.

### AI-Echo Model

The video encoder was a foundation model for echocardiography (Echo-MAE).^13^ It was pretrained by self-supervised masked video modeling on 3.95 million unlabeled B-mode clips from 115,876 Mayo Clinic TTE studies: the model learned to reconstruct the hidden parts of each clip, and thus to represent cardiac structure and motion without diagnostic labels. This pretraining lets the fine-tuning learn from fewer labeled studies. The encoder converted each B-mode clip of a study, from all views, into a feature representation. A study-level attention module combined all clips into 1 prediction. We fine-tuned the model end to end in the development cohort to classify each study into 3 ordered classes: normal coronaries or minimal CAD, mild or moderate CAD, and obstructive CAD. The AI-echo score was the predicted probability of obstructive CAD. All analyses and thresholds used only this score. We trained 5 models by 5-fold cross-validation. For the test cohorts, we averaged the log-odds of the 5 models and applied a Platt calibration fitted on the out-of-fold predictions. We then locked the model, the calibration, and the thresholds, and scored each test cohort once (Supplemental Methods S3).

### Baseline Model

We fitted a baseline model, a logistic regression on the development cohort with age, sex, smoking, hypertension, diabetes, hyperlipidemia, LVEF (from the TTE report or, when absent, TTE measurements), and RWMA (Supplemental Methods S4). Risk factors were defined by diagnosis codes on or before the TTE. Studies with a missing baseline-model variable (3.5% of the development cohort and 1.3% to 2.5% of each test cohort) were not used to fit or evaluate the baseline model.

In addition, the American Heart Association Predicting Risk of Cardiovascular Disease Events (PREVENT) ASCVD score^14^ was calculated from age, sex, systolic blood pressure, total and high-density lipoprotein (HDL) cholesterol, estimated glomerular filtration rate, diabetes, smoking, antihypertensive treatment, and statin use. Inputs came from the 365 days before the TTE, and the score was calculated only when every predictor was inside the published bounds (age 30 to 79 years).

### Subgroups

We analyzed subgroups by sex, left ventricular (LV) phenotype, coronary reference test, care setting of the coronary reference test (outpatient vs emergency department [ED] or inpatient), and the interval from TTE to the coronary reference test, and in patients undergoing an outpatient coronary reference test with a preserved LVEF and no RWMA. We defined 4 LV phenotypes by LVEF and RWMA: a preserved LVEF (>50%) without RWMA, a preserved LVEF with RWMA, a reduced LVEF (≤50%) with global hypokinesis, and a reduced LVEF with RWMA. LV phenotype could not be assessed in a small proportion of patients (1.7% to 3.8% depending on the cohort) because the needed information could not be obtained from the TTE report (Supplemental Methods S4). The ED or inpatient group was heterogeneous and included both acute coronary syndrome presentations and presentations for other indications. The Supplement reports the other demographic and risk factor subgroups.

### Statistical Analysis

We summarized discrimination by the area under the receiver operating characteristic curve (AUROC) and the area under the precision-recall curve (AUPRC), and calibration by the Brier score, the adaptive calibration error (ACE), and reliability plots. In the out-of-fold predictions, we selected the Youden J threshold^15^ and applied it unchanged to each test cohort. The Supplement reports a second prespecified threshold, for 90% sensitivity. We obtained 95% confidence intervals (CIs) from 2,000 patient-clustered bootstrap resamples. We compared AUROCs with the paired DeLong test^16^ in each test cohort and tested the trend of the AI-echo score across the 7 coronary disease categories with the Jonckheere–Terpstra test.^17,18^ We did not report a subgroup with fewer than 10 studies with or without obstructive CAD, and we did not pool the per-site estimates, except to describe the AI result by coronary disease category in the pooled test cohorts. The subgroup analyses were descriptive, and the P values were not adjusted for multiple comparisons. Analyses used Python 3.13, PyTorch 2.12, and scikit-learn 1.8.^19^ Patient-level data, code, and model weights are not publicly available because of institutional policy.

## RESULTS

### Study Population

The development cohort comprised 12,231 Rochester patients. The test cohorts comprised 1,323 internal, 3,133 Arizona, 6,189 Florida, and 5,814 MCHS patients, each with 1 study (Table 1, Supplemental Figure S1). The prevalence of obstructive CAD was 30.6% in the development cohort and 23.3% to 46.6% in the test cohorts. MCHS differed most from the development cohort, with more ED or inpatient coronary reference tests (54.1% vs 28.9%), more invasive angiography (89.6% vs 56.6%), and a lower median LVEF (57% vs 60%). The LVEF was preserved without a RWMA in 52.9% to 80.8% of test patients.

### Detection of Obstructive CAD

The AUROC was 0.88 (95% confidence interval [CI]: 0.87–0.88) in the 5-fold cross-validation (out-of-fold) predictions in the development cohort, 0.88 (95% CI: 0.86–0.90) in the internal test cohort, 0.87 (95% CI: 0.86–0.88) in Arizona, 0.86 (95% CI: 0.85–0.87) in Florida, and 0.85 (95% CI: 0.84–0.86) in MCHS (Table 2, Figure 1). The AUPRC was 0.68 to 0.84 in the test cohorts, reflecting differences in disease prevalence across the populations (Table 2). At the prespecified optimal threshold (Youden J), the sensitivity was 78.4% to 83.5%, and the specificity was 68.0% to 77.4%. The positive predictive value was 50.5% to 69.5%, and the negative predictive value was 82.5% to 92.1% (Table 2). At the threshold set for 90% sensitivity in the development cohort, the sensitivity was 87.9% to 91.7%, and the negative predictive value was 88.0% to 94.6% (Supplemental Table S1). The ACE was 0.02 in the internal cohort and in Arizona. The model mildly overestimated the observed risk at higher scores in Florida (ACE, 0.04) and underestimated it in MCHS (ACE, 0.05) (Supplemental Figure S2).

**Figure 1.**
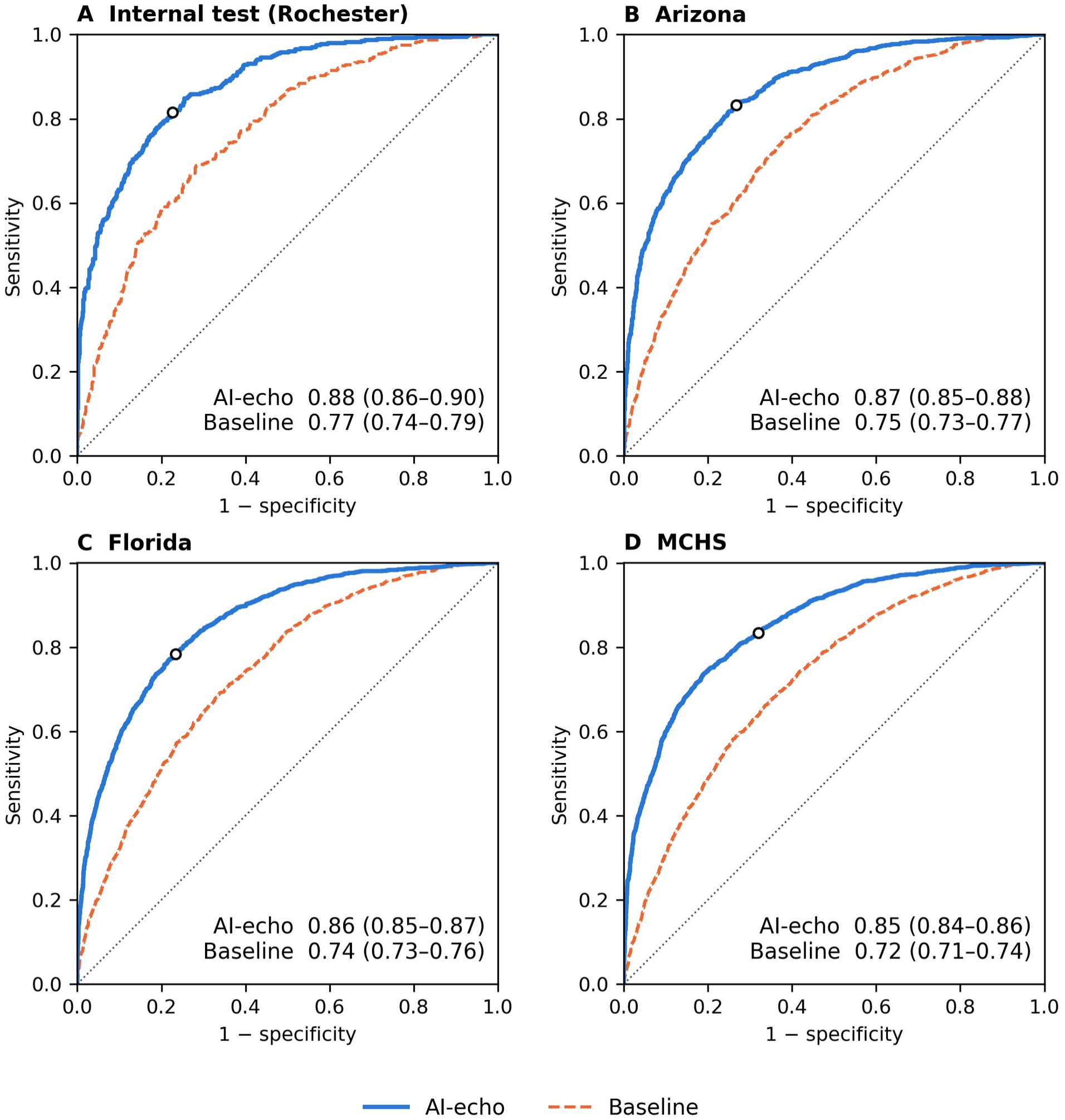
Receiver operating characteristic curves for the detection of obstructive CAD. AI-echo model (solid, blue) and baseline model (dashed, orange) in **(A)** the internal test cohort, **(B)** Arizona, **(C)** Florida, and **(D)** MCHS. Each panel shows the AUROC (95% CI) of both models in the studies with complete data for the baseline model (complete cases: n = 1,290 [A], 3,083 [B], 6,043 [C], 5,736 [D]); the AUROCs for all studies and the difference between the models (95% CI, P) are reported in the Results. The circle marks the Youden J threshold, selected in the development cohort. Baseline model: logistic regression on age, sex, smoking, hypertension, diabetes, hyperlipidemia, LVEF, and RWMA.

**Table 2.** Performance of the AI-echo model for the detection of obstructive CAD.

|  | **Development (out of fold)** | **Internal test** | **Arizona** | **Florida** | **MCHS** |
|---|---|---|---|---|---|
| Studies | 12,231 | 1,323 | 3,133 | 6,189 | 5,814 |
| Obstructive CAD, n (%) | 3,742 (30.6) | 402 (30.4) | 1,123 (35.8) | 1,443 (23.3) | 2,708 (46.6) |
| AUROC (95% CI) | 0.88 (0.87–0.88) | 0.88 (0.86–0.90) | 0.87 (0.86–0.88) | 0.86 (0.85–0.87) | 0.85 (0.84–0.86) |
| AUPRC (95% CI) | 0.78 (0.77–0.79) | 0.79 (0.75–0.82) | 0.80 (0.78–0.82) | 0.68 (0.66–0.71) | 0.84 (0.83–0.85) |
| **At the Youden-J threshold** |  |  |  |  |  |
| Sensitivity, % (95% CI) | 81.5 (80.2–82.8) | 81.6 (77.8–85.3) | 83.3 (81.1–85.4) | 78.4 (76.0–80.5) | 83.5 (82.1–84.8) |
| Specificity, % (95% CI) | 76.9 (76.0–77.8) | 77.4 (74.7–80.0) | 73.2 (71.4–75.2) | 76.6 (75.4–77.9) | 68.0 (66.4–69.6) |
| PPV, % (95% CI) | 60.9 (59.5–62.2) | 61.2 (56.9–65.5) | 63.5 (61.0–66.0) | 50.5 (48.3–52.6) | 69.5 (67.8–71.0) |
| NPV, % (95% CI) | 90.4 (89.7–91.1) | 90.6 (88.5–92.5) | 88.7 (87.2–90.2) | 92.1 (91.2–92.9) | 82.5 (81.1–84.0) |

**Legend.** AUROC and AUPRC (95% CI); sensitivity, specificity, and predictive values in % (95% CI). The Youden J threshold (0.28) was selected in the development cohort out-of-fold predictions and applied unchanged to each test cohort. 95% CIs: 2,000 patient-clustered bootstrap resamples. Predictive values reflect the prevalence of each cohort. AUPRC = area under the precision-recall curve; AUROC = area under the receiver operating characteristic curve; NPV = negative predictive value; OOF = out-of-fold; PPV = positive predictive value.

The baseline model (Supplemental Table S2) had an AUROC of 0.77 (95% CI: 0.74–0.79), 0.75 (95% CI: 0.73–0.77), 0.74 (95% CI: 0.73–0.76), and 0.72 (95% CI: 0.71–0.74) in the internal, Arizona, Florida, and MCHS cohorts, respectively. In the same studies, the AI-echo AUROC was 0.85 to 0.88. It exceeded the baseline model by 0.12 (95% CI: 0.09–0.14), 0.12 (95% CI: 0.10–0.14), 0.12 (95% CI: 0.10–0.13), and 0.13 (95% CI: 0.12–0.14) in the internal, Arizona, Florida, and MCHS cohorts, respectively (P<0.001 in each cohort) (Figure 1).

In patients in whom the PREVENT score could be calculated with complete information (6,682 of 16,459 test patients, 40.6%), the PREVENT score had an AUROC of 0.65 to 0.70 across the 4 test cohorts, and the AI-echo exceeded it by 0.15 to 0.21 (P<0.001 in each cohort) (Supplemental Table S3).

The AI-echo score increased with the severity of coronary disease in each test cohort (Jonckheere–Terpstra P<0.001) (Figure 2). In the pooled test cohorts, 2,078 of the 2,849 false-positive studies (72.9%) had mild or moderate CAD, and 816 of the 1,022 false-negative studies (79.8%) had obstructive CAD without left main or 3-vessel involvement or a complete occlusion (Figure 3).

**Figure 2.**
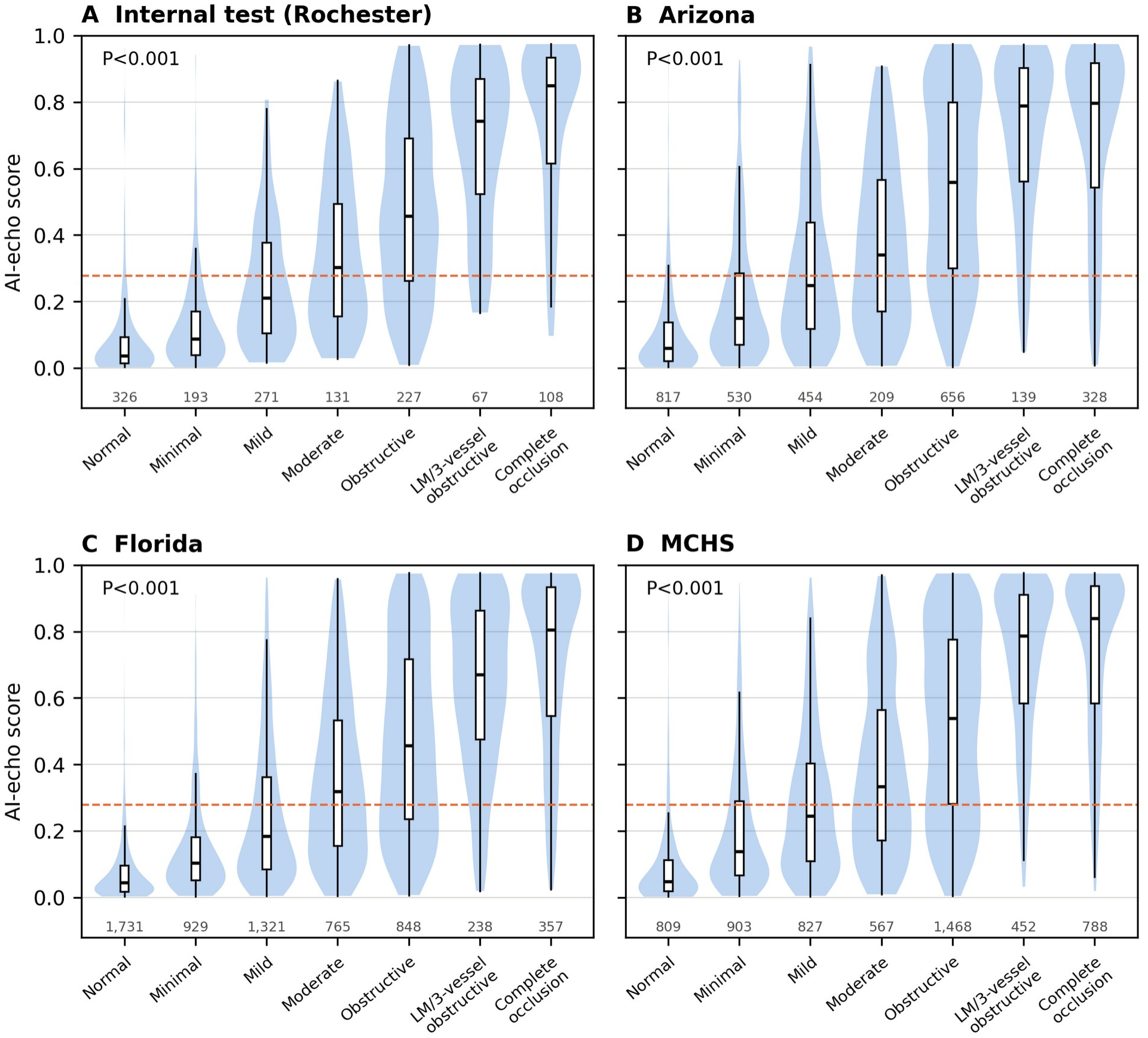
AI-echo score across the categories of coronary disease severity. AI-echo score by coronary disease category in **(A)** the internal test cohort, **(B)** Arizona, **(C)** Florida, and **(D)** MCHS. The categories are normal coronaries, minimal CAD, mild CAD, moderate CAD, obstructive CAD, obstructive CAD with left main (LM) or 3-vessel involvement, and obstructive CAD with a complete occlusion (Table 1). Violin: distribution of the AI-echo score (kernel density estimate, limited to the range of the category’s scores; each violin has the same maximum width). Box: median and interquartile range (IQR); whiskers: the most extreme values within 1.5 × IQR; numbers: studies per category; dashed line: Youden J threshold. P values: Jonckheere–Terpstra test for trend.

**Figure 3.**
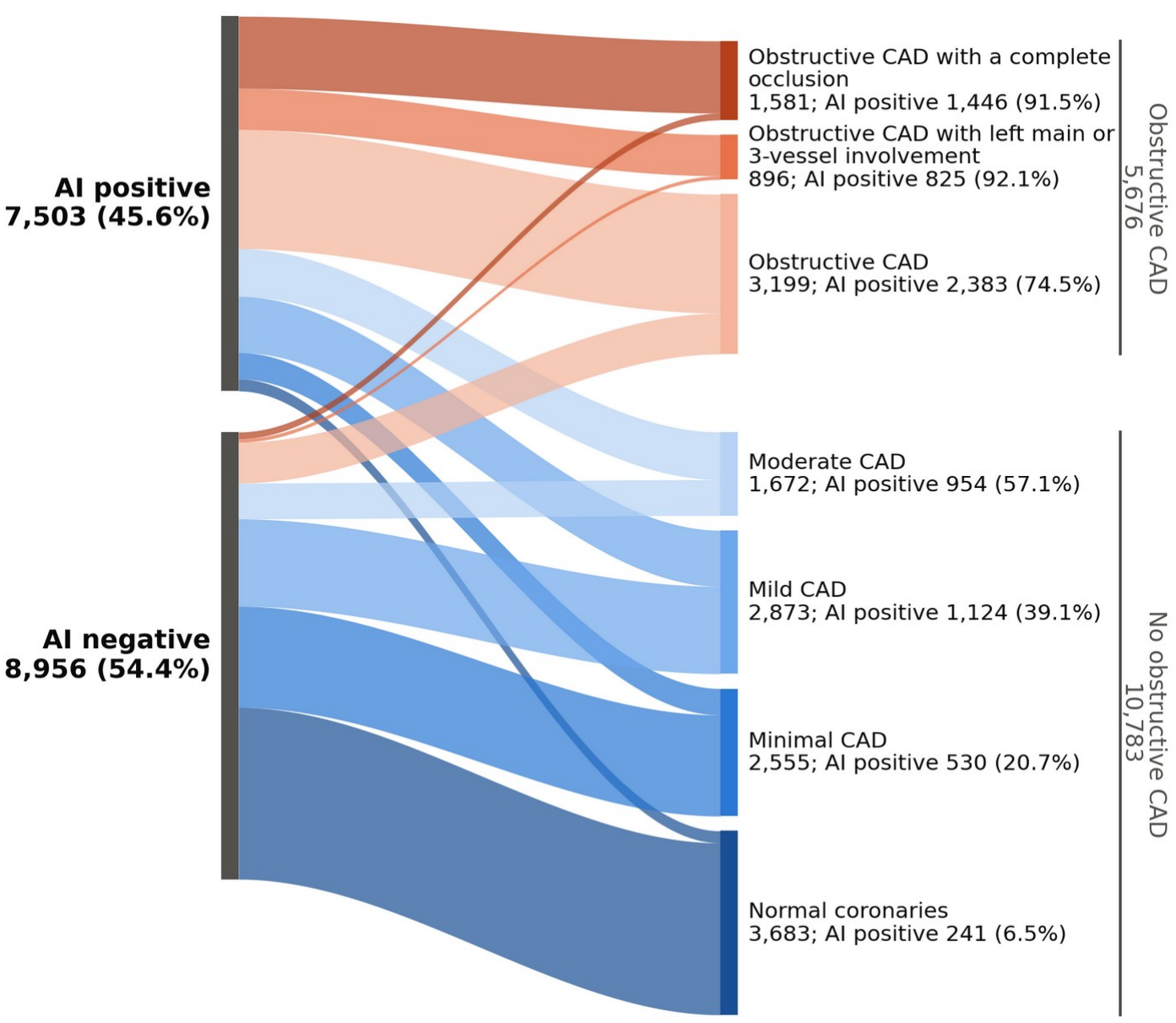
AI result by coronary disease category in the pooled test cohorts. Studies of the internal, Arizona, Florida, and MCHS test cohorts (n=16,459), pooled for description. Left: the AI result at the Youden J threshold (AI positive: a score at or above the threshold). Right: the coronary disease categories (Table 1), with the number of studies and the number and percentage that were AI positive. The width of each band is the number of studies of 1 AI result in 1 category, and its color is the category: blue shades, no obstructive CAD (normal coronaries to moderate CAD); red shades, obstructive CAD. A band from AI positive to a blue category is a false positive, and a band from AI negative to a red category is a false negative. The top of AI negative is level with the top of moderate CAD.

### Subgroups

With a preserved LVEF and no RWMA (52.9% to 80.8% of test patients), the AUROC was 0.86 (95% CI: 0.84–0.89), 0.85 (95% CI: 0.83–0.87), 0.85 (95% CI: 0.83–0.86), and 0.83 (95% CI: 0.82–0.85) in the internal, Arizona, Florida, and MCHS cohorts, respectively, with a prevalence of obstructive CAD of 20% to 39% (Table 3, Figure 4, Supplemental Table S4). The AUROC was 0.85 to 0.87 with a preserved LVEF and a RWMA, and 0.87 to 0.89 with a reduced LVEF and a RWMA. With a reduced LVEF and global hypokinesis, it was 0.78 to 0.82 in the external cohorts, the lowest point estimate of the 4 phenotypes.

**Table 3.** AI-echo discrimination in subgroups.

| **Subgroup** | **Internal test** | **Arizona** | **Florida** | **MCHS** |
|---|---|---|---|---|
| All | 0.88 (0.86–0.90); 1,323 (30%) | 0.87 (0.86–0.88); 3,133 (36%) | 0.86 (0.85–0.87); 6,189 (23%) | 0.85 (0.84–0.86); 5,814 (47%) |
| **Sex** |  |  |  |  |
| Female | 0.89 (0.86–0.92); 553 (19%) | 0.86 (0.83–0.88); 1,142 (21%) | 0.87 (0.85–0.89); 2,694 (14%) | 0.84 (0.82–0.85); 2,377 (37%) |
| Male | 0.86 (0.83–0.89); 765 (39%) | 0.86 (0.84–0.87); 1,988 (44%) | 0.83 (0.82–0.84); 3,447 (31%) | 0.85 (0.84–0.87); 3,411 (53%) |
| **LV phenotype** |  |  |  |  |
| Preserved LVEF, no RWMA | 0.86 (0.84–0.89); 925 (24%) | 0.85 (0.83–0.87); 2,179 (29%) | 0.85 (0.83–0.86); 5,000 (20%) | 0.83 (0.82–0.85); 3,075 (39%) |
| Preserved LVEF with RWMA | 0.87 (0.80–0.93); 106 (52%) | 0.86 (0.81–0.91); 274 (72%) | 0.86 (0.81–0.89); 306 (50%) | 0.85 (0.81–0.87); 774 (67%) |
| Reduced LVEF, global hypokinesis | 0.89 (0.81–0.95); 94 (28%) | 0.82 (0.76–0.87); 256 (26%) | 0.78 (0.71–0.83); 346 (22%) | 0.81 (0.77–0.84); 724 (33%) |
| Reduced LVEF with RWMA | 0.89 (0.84–0.94); 153 (56%) | 0.87 (0.84–0.91); 371 (57%) | 0.88 (0.85–0.92); 384 (49%) | 0.88 (0.86–0.90); 1,132 (61%) |
| **Coronary reference test** |  |  |  |  |
| Coronary CTA | 0.91 (0.87–0.94); 574 (14%) | 0.85 (0.80–0.90); 915 (7%) | 0.86 (0.83–0.89); 2,541 (6%) | 0.79 (0.72–0.86); 605 (8%) |
| Invasive angiography | 0.84 (0.81–0.87); 749 (43%) | 0.84 (0.82–0.86); 2,218 (48%) | 0.82 (0.80–0.83); 3,648 (35%) | 0.84 (0.83–0.85); 5,209 (51%) |
| **Setting** |  |  |  |  |
| Outpatient | 0.88 (0.86–0.90); 962 (24%) | 0.87 (0.85–0.89); 1,975 (28%) | 0.86 (0.84–0.87); 5,014 (19%) | 0.84 (0.83–0.86); 2,666 (35%) |
| ED/inpatient | 0.86 (0.82–0.90); 361 (47%) | 0.85 (0.83–0.87); 1,158 (50%) | 0.85 (0.82–0.87); 1,175 (41%) | 0.85 (0.84–0.87); 3,148 (56%) |
| Outpatient, preserved LVEF, no RWMA | 0.87 (0.84–0.90); 764 (21%) | 0.85 (0.83–0.87); 1,620 (24%) | 0.85 (0.84–0.86); 4,291 (17%) | 0.83 (0.81–0.84); 1,820 (32%) |
| **TTE to coronary reference test** |  |  |  |  |
| Same day or 1 day before | 0.90 (0.87–0.94); 370 (32%) | 0.87 (0.84–0.89); 800 (50%) | 0.89 (0.87–0.91); 1,187 (30%) | 0.86 (0.84–0.87); 2,478 (58%) |
| 2–7 days | 0.88 (0.83–0.92); 287 (31%) | 0.86 (0.83–0.89); 654 (36%) | 0.87 (0.84–0.89); 908 (24%) | 0.85 (0.82–0.87); 809 (44%) |
| 8–30 days | 0.88 (0.84–0.93); 225 (28%) | 0.87 (0.84–0.90); 662 (28%) | 0.85 (0.82–0.87); 1,263 (19%) | 0.85 (0.82–0.87); 898 (36%) |
| >30 days | 0.86 (0.82–0.89); 441 (29%) | 0.86 (0.84–0.88); 1,017 (30%) | 0.84 (0.82–0.86); 2,831 (23%) | 0.84 (0.82–0.86); 1,629 (36%) |

**Legend.** Each cell: AUROC (95% CI); number of studies (prevalence of obstructive CAD). Preserved LVEF: >50%. Reduced LVEF: ≤50%. Sites are not pooled. A subgroup with fewer than 10 studies with or without obstructive CAD is not reported. The ED or inpatient group includes both acute and nonacute presentations. These data are also shown in Figure 4. ED = emergency department; LVEF = left ventricular ejection fraction; RWMA = regional wall motion abnormality; TTE = transthoracic echocardiography.

**Figure 4.**
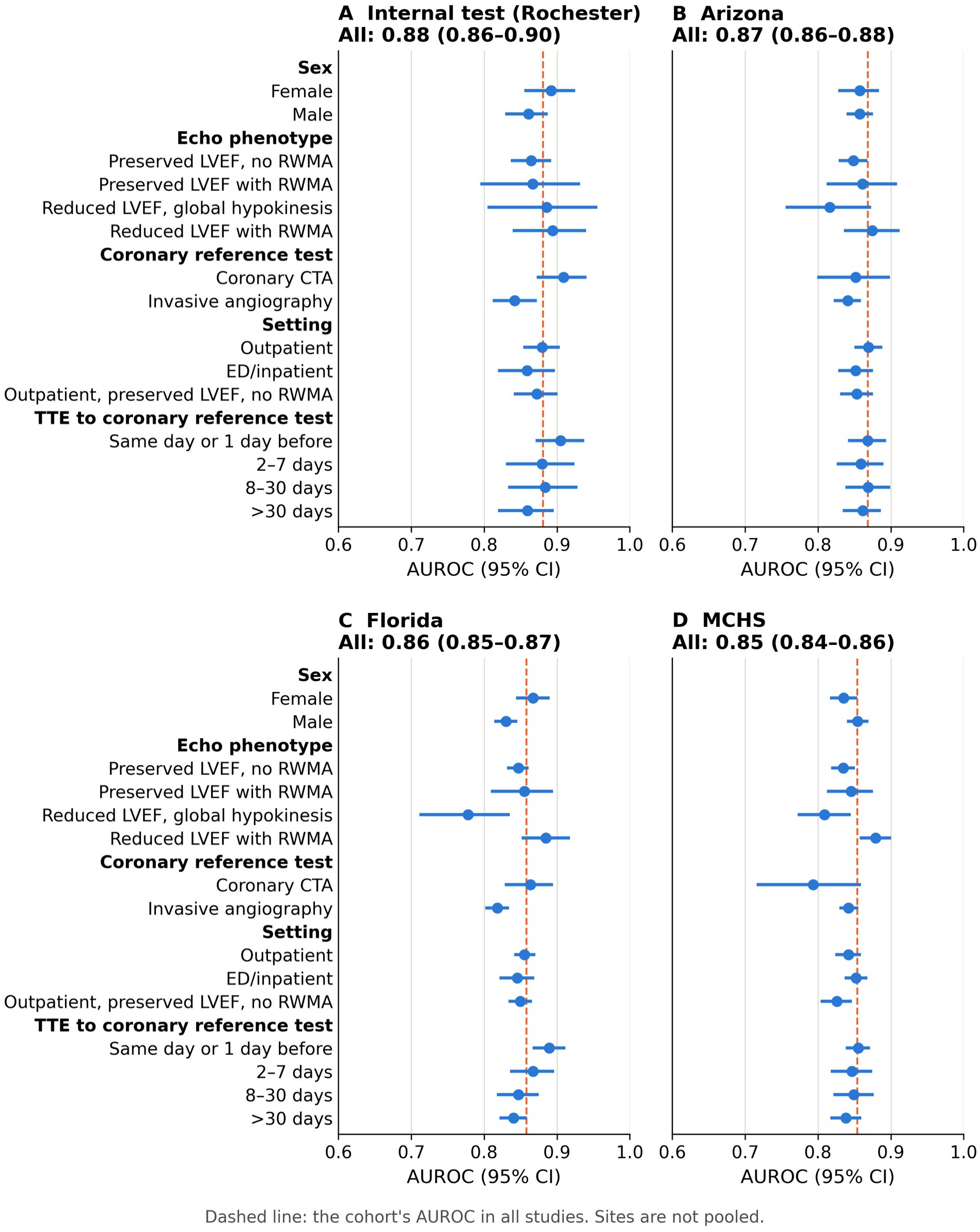
AI-echo discrimination across subgroups. AUROC (95% CI) by sex, LV phenotype, coronary reference test, care setting, and interval from TTE to the coronary reference test in **(A)** the internal test cohort, **(B)** Arizona, **(C)** Florida, and **(D)** MCHS. The dashed line is the overall AUROC of the cohort. The data are also in Table 3.

The AUROC across the 4 test cohorts was 0.79 to 0.91 for coronary CTA and 0.82 to 0.84 for invasive angiography (Table 3, Figure 4). Because the invasive angiography labels came from the structured catheterization report and not from the automated abstraction of CTA reports, this result is also a sensitivity analysis that excludes the CTA labels. The lowest reference-test estimate was for coronary CTA in MCHS (0.79; 95% CI: 0.72–0.86), in 605 patients with a prevalence of 8%. The AUROC was 0.84 to 0.88 for an outpatient coronary reference test and 0.85 to 0.86 for an ED or inpatient coronary reference test. In patients undergoing an outpatient coronary reference test with a preserved LVEF and no RWMA, the AUROC was 0.87 (95% CI: 0.84–0.90), 0.85 (95% CI: 0.83–0.87), 0.85 (95% CI: 0.84–0.86), and 0.83 (95% CI: 0.81–0.84) in the internal, Arizona, Florida, and MCHS cohorts, respectively, with a prevalence of obstructive CAD of 17% to 32%. In the studies of this group with complete data for the baseline model, the AI-echo sensitivity at the Youden J threshold was 71.1% to 77.8% and the specificity 73.3% to 82.9%. The baseline-model AUROC was 0.70 to 0.74, and the AI-echo AUROC exceeded it by 0.12 to 0.14 (P<0.001 in each cohort) (Supplemental Table S5, Supplemental Figure S3). The AUROC was 0.86 to 0.90 when the TTE was on the day of or 1 day before the coronary reference test, and 0.84 to 0.86 when the interval was more than 30 days. In patients with an outpatient coronary reference test, the AUROC was 0.83 to 0.92 at each interval from TTE to the coronary reference test in each test cohort. In ED or inpatient presentations, it was 0.83 to 0.88 when the TTE was 7 days or less before the test. At longer intervals it was 0.71 to 0.75 in Florida and, after 30 days, in Arizona, and 0.78 to 0.95 in the other cohorts, with wide CIs (Supplemental Table S6). The AUROC was 0.82 to 0.90 in the demographic and risk factor subgroups (Supplemental Table S7). AUROCs were similar in women and men, with no consistent difference in discrimination by sex (Table 3, Figure 4).

## DISCUSSION

In this large multisite study, AI analysis of routine resting TTE identified obstructive CAD across an internal test cohort and 3 geographically distinct external sites. Performance exceeded a model incorporating cardiovascular risk factors, LVEF, and RWMA, remained strong when conventional echocardiographic findings were absent, and increased across the spectrum of anatomic disease severity. These findings suggest that routine resting echocardiography contains reproducible information about underlying coronary disease beyond conventional clinical and echocardiographic assessment.

### Coronary Disease Beyond Conventional Echocardiographic Findings

Prior studies establish that echocardiography contains information related to coronary disease but leave important questions unresolved. Yuan et al.^7^ predicted coronary artery calcium from resting TTE, demonstrating a signal of atherosclerotic burden but not directly addressing luminal stenosis. Upton et al.^9^ achieved high performance for severe CAD using stress echocardiography, where ischemia is deliberately provoked, while Guo et al.^8^ predicted angiographically defined CAD from resting videos in relatively small, selected cohorts. What remained unknown was whether routine resting TTE could recover anatomically meaningful information about coronary stenosis at scale. Here, models trained against coronary CTA and invasive angiography generalized across geographically distinct populations, and AI-echo scores tracked the full spectrum of anatomic disease severity.

The comparison with conventional risk factors may help explain this additional information. Hypertension, diabetes, hyperlipidemia, and smoking are generally represented as cross-sectional variables, although their effects depend on duration, severity, treatment, susceptibility, and interaction over time. Coronary artery calcium predicts cardiovascular outcomes in part because it integrates these exposures into disease that has actually developed, effectively capturing the area under the curve of lifetime atherosclerotic risk. The AI-echo model may be performing an analogous task, using the cardiac phenotype to integrate years of exposure, susceptibility, disease, and treatment that are incompletely represented by a structured clinical history. Its advantage may therefore arise not from a single previously unrecognized abnormality, but from combining multiple individually nonspecific features. The progressive relationship between AI-echo score and disease severity, with classification errors concentrated in intermediate rather than extreme disease categories, is consistent with this interpretation.

Performance was consistent across the prespecified subgroups. The AUROC was 0.87 to 0.90 in patients younger than 65 years and 0.82 to 0.85 in those 65 years or older; the reasons for the lower point estimates in older patients were not established. The AUROC was 0.84 to 0.89 across the smoking, hypertension, diabetes, and hyperlipidemia subgroups (Supplemental Table S7). It was similar in women and men and in outpatient and ED or inpatient coronary reference test settings, although the lower prevalence of disease in women was accompanied by a lower positive predictive value (PPV) at the fixed threshold; the higher AUROC in women in Florida was not consistent across sites and may reflect differences in case mix. The lowest estimates were in ED or inpatient studies with a TTE more than 30 days before the coronary reference test, where the CIs were wide; the model is best supported when the TTE is close to the coronary test.

### From Coronary Disease Recognition to Clinical Action

Conventional resting echocardiography raises suspicion for CAD primarily after disease has produced recognizable myocardial consequences, such as RWMA or reduced LVEF. The potential clinical value of an additional coronary signal may therefore be greatest in patients with preserved LVEF and no RWMA, particularly outpatients in whom the echocardiogram would otherwise provide little reason to suspect CAD. Performance remained strong in this population and consistently exceeded the baseline model across all 4 cohorts. AI-echo would not replace an anatomic coronary test; its potential role is to identify patients in whom coronary disease might otherwise remain unrecognized.

The value of this approach will ultimately depend on whether the information changes care that would otherwise have remained unchanged. In patients already proceeding to coronary CTA or angiography, an AI prediction may add little. In patients undergoing TTE for another indication, an elevated score could prompt reconsideration of coronary disease, optimization of preventive therapy, or additional testing when appropriate. A useful system would increase recognition of actionable disease without making an elevated score an automatic indication for invasive testing. Prospective deployment should therefore determine how often AI identifies previously unrecognized CAD, what additional testing it generates, and whether recognition leads to meaningful changes in diagnosis or preventive treatment.

### Limitations

This study was retrospective and included patients selected for anatomic coronary evaluation, so performance in an unselected TTE population may differ. Although testing included 3 geographically distinct external sites, all were within one health system and had limited racial and ethnic diversity (Table 1), so validation at an independent institution in more diverse populations and prospective validation are still needed. Coronary anatomy was derived from clinical reports rather than uniform core-laboratory review, and differences between coronary CTA and invasive angiography and the interval between TTE and coronary testing may have introduced misclassification. The baseline model did not capture the full information available to a treating clinician, and the imaging features responsible for prediction remain unknown. Most importantly, retrospective discrimination does not establish clinical utility.

### Conclusions

Routine resting TTE contains a reproducible coronary disease signal beyond conventional risk factors and echocardiographic findings. Whether this signal can improve recognition of otherwise unsuspected CAD and preventive treatment requires prospective evaluation.

## Data Availability

Aggregate results are included in the manuscript and supplemental material. Patient-level data are not publicly available to protect patient privacy. Inquiries may be directed to the corresponding author.

## Abbreviations

ACE: adaptive calibration error
AI: artificial intelligence
ASCVD: atherosclerotic cardiovascular disease
AUPRC: area under the precision-recall curve
AUROC: area under the receiver operating characteristic curve
CAD: coronary artery disease
CI: confidence interval
CAD-RADS: Coronary Artery Disease Reporting and Data System
CTA: computed tomography angiography
ED: emergency department
HDL: high-density lipoprotein
LV: left ventricle
LVEF: left ventricular ejection fraction
MCHS: Mayo Clinic Health System
PPV: positive predictive value
PREVENT: Predicting Risk of Cardiovascular Disease Events
RWMA: regional wall motion abnormality
TTE: transthoracic echocardiography

---

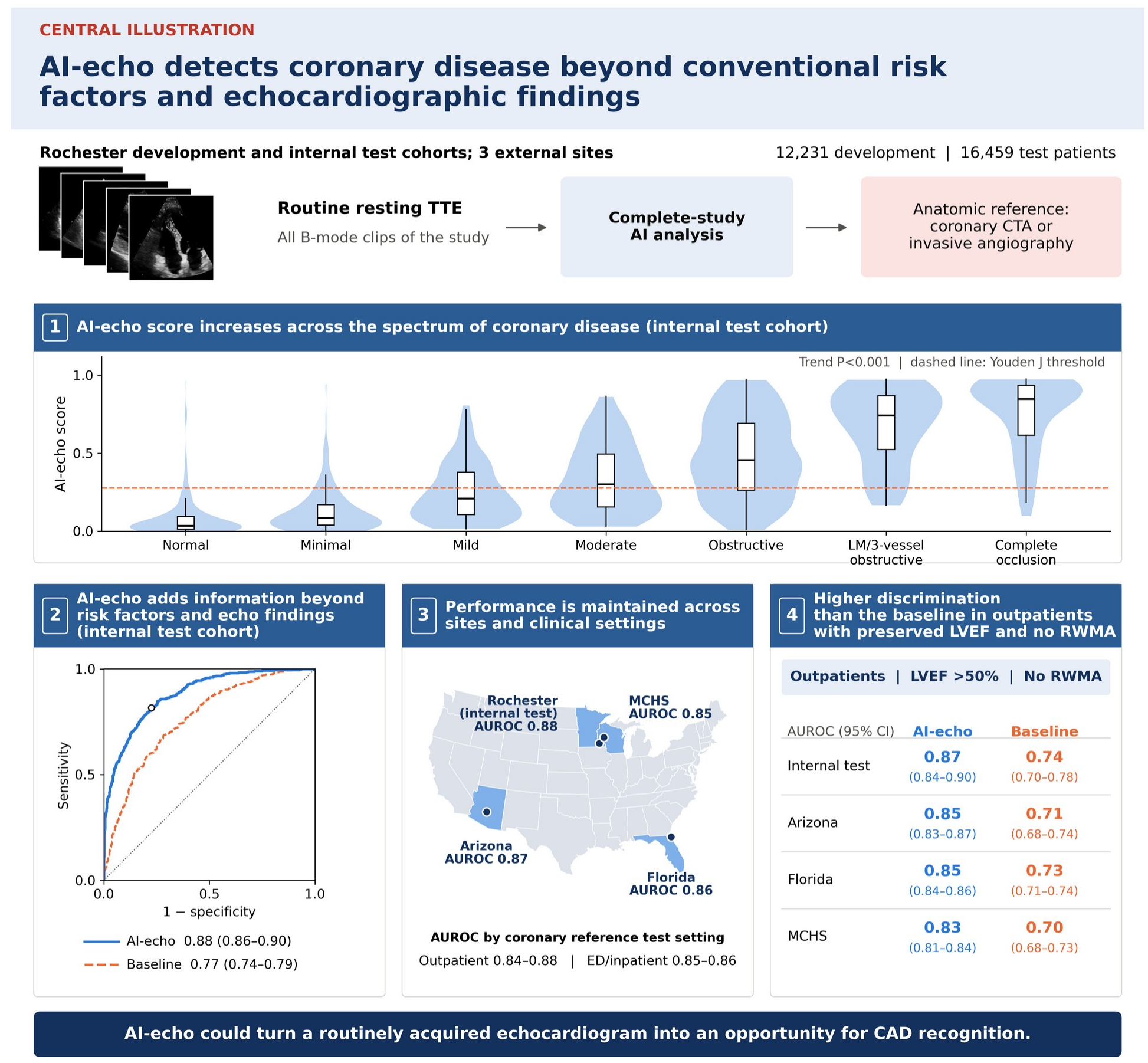
Central Illustration. AI analysis of the routine echocardiogram to detect obstructive coronary artery disease. The AI-echo model analyzed all B-mode clips of a routine resting TTE; coronary CTA or invasive angiography was the reference standard. The model was developed in 12,231 Rochester patients and tested in the Rochester internal cohort (n=1,323), Arizona (n=3,133), Florida (n=6,189), and MCHS (n=5,814). (**1**) AI-echo score by coronary disease category in the internal test cohort (violin: distribution of the score; box: median and IQR; dashed line: Youden J threshold; P: Jonckheere–Terpstra test for trend). (**2**) Receiver operating characteristic curves of AI-echo and the baseline model in the internal test cohort. The AI-echo AUROC is for all studies; the baseline-model AUROC is for the studies with complete data for the baseline model. (**3**) The 4 sites, with the AI-echo AUROC of each test cohort, and the range of the AUROC across the test cohorts for an outpatient and for an ED or inpatient coronary reference test. (**4**) AUROC (95% CI) of AI-echo and the baseline model in patients undergoing an outpatient coronary reference test with a preserved LVEF and no RWMA, in the studies with complete data for the baseline model.

