## Supplemental Methods, Tables S1-S7, and Figures S1-S3 for "Artificial Intelligence Analysis of Routine Echocardiography to Detect Obstructive Coronary Artery Disease: A Multisite Study"


#### CONTENTS


Supplemental Methods S1. Cohort Construction and Exclusions

Supplemental Methods S2. Coronary Disease Definition and Reference Standard

Supplemental Methods S3. AI-Echo Model and Baseline Model

Supplemental Methods S4. Statistical Analysis

Supplemental Table S1. Operating characteristics at the threshold set for 90% sensitivity

Supplemental Table S2. The baseline logistic regression model

Supplemental Table S3. The PREVENT-ASCVD score and the AI-echo model in complete cases

Supplemental Table S4. AI-echo performance in all subgroups

Supplemental Table S5. AI-echo and the baseline model in outpatients with a preserved LVEF and no RWMA

Supplemental Table S6. AI-echo discrimination by care setting and interval from TTE to the coronary reference test

Supplemental Table S7. AI-echo performance in demographic and risk factor subgroups

Supplemental Figure S1. Study flow

Supplemental Figure S2. Calibration

Supplemental Figure S3. AI-echo and the baseline model in outpatients with a preserved LVEF and no RWMA

### SUPPLEMENTAL METHODS

#### S1. Cohort Construction and Exclusions

The other major cardiac procedures that excluded a study when done before the TTE were valve surgery or transcatheter valve intervention, a pacemaker or implantable cardioverter-defibrillator, mechanical circulatory support or extracorporeal membrane oxygenation, heart transplantation, major aortic surgery, congenital repair, alcohol septal ablation, pericardiectomy, and a maze procedure. A bicuspid aortic valve and an unrepaired patent foramen ovale were not major congenital heart disease; a repaired patent foramen ovale counted as a congenital repair. We excluded a same-day TTE and coronary reference test without recorded start times. Invasive angiography took precedence over coronary CTA regardless of the result of either test. Supplemental Figure S1 shows the study flow.

#### S2. Coronary Disease Definition and Reference Standard

The coronary disease category came from the maximum stenosis in the left main, left anterior descending, left circumflex, and right coronary arteries and their branches, with the thresholds in the Table 1 legend. When a report described a stenosis as borderline between 2 categories, the abstraction recorded the more severe of the stated grades. A vessel that the report described as difficult to assess was recorded as not evaluable. In the cardiologist's review of 100 randomly sampled CTA reports (seeing only the clinical report and no model output), 6 reports were not evaluable and were excluded; among the 94 evaluable reports, the automated abstraction agreed with the cardiologist on the coronary disease category in 90 of 94 (95.7%; linear-weighted $\kappa = 0.96$) and on obstructive CAD in 93 of 94 (98.9%; $\kappa = 0.90$). The CTA extraction prompt is available from the corresponding author.

#### S3. AI-Echo Model and Baseline Model

The model used every B-mode clip of a study, with no view classification or view selection. Each B-mode clip gave 24 grayscale frames of 256 × 256 pixels, with the text overlays masked. The video encoder was a VideoMAE V2 Base model[20] pretrained on 3.95 million unlabeled B-mode echocardiography clips from 115,876 TTE studies. We trained each fold model for 40 epochs and used its final weights, without checkpoint selection. The Youden J threshold (0.28) and the 90% sensitivity threshold (0.17) came from the out-of-fold scores. Supplemental Table S2 gives the baseline-model variables and the fitted baseline model.

#### S4. Statistical Analysis

The AUPRC was the average precision. The 90% sensitivity threshold was the highest threshold with an out-of-fold sensitivity of at least 90%. The ACE was the mean absolute difference between the mean score and the observed frequency in 10 equal-frequency bins.[21] LVEF came from the TTE report or, when the report gave none, from the TTE measurements. A study with an LVEF >50% and no wall motion statement was classified as without RWMA; the same LVEF fallback and RWMA rule were used for the baseline model. Without these studies (1.8% to 3.2% of the test studies with a preserved LVEF and no RWMA), the AUROC in that phenotype was 0.83 to 0.86. Care setting came from the hospital status of the angiography or the encounter type of the CTA (i.e., the setting of the coronary reference test).

### SUPPLEMENTAL TABLES

#### Supplemental Table S1. Operating characteristics at the threshold set for 90% sensitivity

| | Development (out of fold) | Internal test | Arizona | Florida | MCHS |
|---|---|---|---|---|---|
| **At the 90% OOF-sensitivity threshold** | | | | | |
| Sensitivity, % (95% CI) | 90.0 (89.0–91.0) | 90.3 (87.4–93.0) | 91.5 (89.8–93.2) | 87.9 (86.1–89.6) | 91.7 (90.6–92.7) |
| Specificity, % (95% CI) | 63.1 (62.1–64.1) | 62.9 (59.6–65.8) | 58.1 (56.0–60.2) | 64.2 (62.9–65.6) | 53.5 (51.7–55.2) |
| PPV, % (95% CI) | 51.8 (50.6–53.0) | 51.5 (47.6–55.1) | 54.9 (52.7–57.1) | 42.8 (41.0–44.6) | 63.2 (61.7–64.7) |
| NPV, % (95% CI) | 93.5 (92.9–94.1) | 93.7 (91.7–95.5) | 92.5 (91.0–93.9) | 94.6 (93.8–95.4) | 88.0 (86.6–89.5) |

**Legend.** Sensitivity, specificity, and predictive values in % (95% CI). The threshold (0.17) was selected in the development cohort out-of-fold predictions and applied unchanged to each test cohort; the development values are therefore in-sample. 95% CIs: 2,000 patient-clustered bootstrap resamples. NPV = negative predictive value; OOF = out-of-fold; PPV = positive predictive value.

### Supplemental Table S2. The baseline logistic regression model

| Variable | Mean | SD | Coefficient per SD | OR per SD |
| --- | --- | --- | --- | --- |
| Intercept | | | −1.08 | |
| Age, years | 65.28 | 14.00 | 0.61 | 1.84 |
| Male sex | 0.57 | 0.49 | 0.38 | 1.46 |
| Former smoker | 0.38 | 0.49 | 0.15 | 1.17 |
| Current smoker | 0.07 | 0.26 | 0.20 | 1.22 |
| Hypertension | 0.63 | 0.48 | 0.13 | 1.14 |
| Diabetes | 0.25 | 0.43 | 0.26 | 1.30 |
| Hyperlipidemia | 0.60 | 0.49 | 0.31 | 1.36 |
| LVEF, % | 56.59 | 12.37 | 0.01 | 1.01 |
| RWMA | 0.19 | 0.40 | 0.51 | 1.66 |

**Legend.** The model was an unpenalized logistic regression, fitted on the 11,808 development studies with every variable (3,598 with obstructive CAD); 423 studies with a missing variable were not used. Hypertension (ICD-10-CM I10–I16; ICD-9-CM 401–405), diabetes (E08–E13; 250), and hyperlipidemia (E78.0–E78.5; 272.0–272.4) were present when a code was recorded on or before the TTE; LVEF (from the TTE report or, when absent, TTE measurements) and RWMA (classifying LVEF >50% with no wall motion statement as without RWMA) followed Supplemental Methods S4. Each variable was standardized as $(x - \text{mean})/\text{SD}$ with the development mean and SD; binary variables are 0 or 1, so their mean is the proportion. Never smoker is the reference for smoking. The predicted log-odds is the intercept plus the sum of each coefficient times the standardized variable. LVEF = left ventricular ejection fraction; OR = odds ratio; RWMA = regional wall motion abnormality.

### Supplemental Table S3. The PREVENT-ASCVD score and the AI-echo model in complete cases

#### AHA-eligible: age 30 to 79 years, every predictor inside the published bounds

| Cohort | Studies | Obstructive CAD, n (%) | AI-echo AUROC (95% CI) | Baseline model AUROC (95% CI) | PREVENT-ASCVD AUROC (95% CI) | Delta (95% CI) | P |
| --- | --- | --- | --- | --- | --- | --- | --- |
| **Internal test** | 473 | 127 (26.8) | 0.87 (0.84–0.91) | 0.76 (0.71–0.81) | 0.70 (0.64–0.75) | +0.18 (0.12–0.23) | $P<0.001$ |
| **Arizona** | 1,153 | 431 (37.4) | 0.87 (0.84–0.89) | 0.76 (0.73–0.78) | 0.66 (0.63–0.69) | +0.21 (0.17–0.24) | $P<0.001$ |
| **Florida** | 2,616 | 539 (20.6) | 0.85 (0.84–0.87) | 0.74 (0.71–0.76) | 0.70 (0.68–0.72) | +0.15 (0.13–0.18) | $P<0.001$ |
| **MCHS** | 2,440 | 1,159 (47.5) | 0.85 (0.84–0.86) | 0.71 (0.69–0.73) | 0.65 (0.62–0.67) | +0.20 (0.18–0.23) | $P<0.001$ |

#### Clamped bounds: every input present, continuous predictors clipped

| Cohort | Studies | Obstructive CAD, n (%) | AI-echo AUROC (95% CI) | Baseline model AUROC (95% CI) | PREVENT-ASCVD AUROC (95% CI) | Delta (95% CI) | P |
| --- | --- | --- | --- | --- | --- | --- | --- |
| **Internal test** | 724 | 227 (31.4) | 0.87 (0.85–0.90) | 0.75 (0.72–0.79) | 0.70 (0.66–0.73) | +0.18 (0.14–0.21) | $P<0.001$ |
| **Arizona** | 1,872 | 769 (41.1) | 0.87 (0.85–0.89) | 0.73 (0.71–0.76) | 0.66 (0.64–0.69) | +0.21 (0.18–0.23) | $P<0.001$ |
| **Florida** | 3,995 | 956 (23.9) | 0.85 (0.84–0.87) | 0.73 (0.71–0.75) | 0.70 (0.68–0.71) | +0.16 (0.14–0.17) | $P<0.001$ |
| **MCHS** | 3,657 | 1,812 (49.5) | 0.85 (0.84–0.86) | 0.71 (0.69–0.72) | 0.65 (0.63–0.67) | +0.20 (0.18–0.22) | $P<0.001$ |

**Legend.** The 10-year base PREVENT-ASCVD equation[14] was calculated from age, sex, systolic blood pressure, total and HDL cholesterol, estimated glomerular filtration rate, diabetes, smoking, antihypertensive treatment, and statin use. Inputs came from the 365 days before the TTE. The AHA-eligible block includes studies in which age was 30 to 79 years and every predictor was inside the published bounds. The clamped block includes every study with all inputs present and clips the continuous predictors to the published bounds. Each slice is reported on the exact common complete-case intersection of the AI-echo, baseline, and PREVENT-ASCVD models. P: paired DeLong test of the AI-echo and PREVENT-ASCVD AUROCs, two-sided. 95% CIs: 2,000 patient-clustered bootstrap resamples. AI = artificial intelligence; HDL = high-density lipoprotein; MCHS = Mayo Clinic Health System; TTE = transthoracic echocardiography.

### Supplemental Table S4. AI-echo performance in all subgroups

| Subgroup and cohort | Studies | Obstructive CAD, n (%) | AUROC | Sensitivity, % | Specificity, % |
|---|---|---|---|---|---|
| **All** | | | | | |
| Internal test | 1,323 | 402 (30.4) | 0.88 (0.86–0.90) | 81.6 (77.8–85.3) | 77.4 (74.7–80.0) |
| Arizona | 3,133 | 1,123 (35.8) | 0.87 (0.86–0.88) | 83.3 (81.1–85.4) | 73.2 (71.4–75.2) |
| Florida | 6,189 | 1,443 (23.3) | 0.86 (0.85–0.87) | 78.4 (76.0–80.5) | 76.6 (75.4–77.9) |
| MCHS | 5,814 | 2,708 (46.6) | 0.85 (0.84–0.86) | 83.5 (82.1–84.8) | 68.0 (66.4–69.6) |
| **Sex** | | | | | |
| *Female* | | | | | |
| Internal test | 553 | 104 (18.8) | 0.89 (0.86–0.92) | 76.0 (67.6–83.8) | 85.1 (81.8–88.3) |
| Arizona | 1,142 | 243 (21.3) | 0.86 (0.83–0.88) | 71.2 (65.5–76.7) | 82.3 (79.9–84.8) |
| Florida | 2,694 | 370 (13.7) | 0.87 (0.85–0.89) | 67.8 (63.0–72.6) | 86.3 (84.9–87.7) |
| MCHS | 2,377 | 876 (36.9) | 0.84 (0.82–0.85) | 74.0 (71.0–76.9) | 74.9 (72.6–77.2) |
| *Male* | | | | | |
| Internal test | 765 | 295 (38.6) | 0.86 (0.83–0.89) | 83.7 (79.2–87.7) | 70.2 (65.9–74.4) |
| Arizona | 1,988 | 877 (44.1) | 0.86 (0.84–0.87) | 86.5 (84.2–88.7) | 65.9 (63.1–68.7) |
| Florida | 3,447 | 1,064 (30.9) | 0.83 (0.82–0.84) | 82.0 (79.7–84.2) | 67.0 (65.1–68.9) |
| MCHS | 3,411 | 1,812 (53.1) | 0.85 (0.84–0.87) | 88.0 (86.5–89.5) | 61.4 (58.9–63.8) |
| **LV phenotype** | | | | | |
| *Preserved LVEF, no RWMA* | | | | | |
| Internal test | 925 | 221 (23.9) | 0.86 (0.84–0.89) | 74.7 (69.1–80.2) | 80.5 (77.7–83.5) |
| Arizona | 2,179 | 623 (28.6) | 0.85 (0.83–0.87) | 77.7 (74.3–80.9) | 75.3 (73.1–77.4) |
| Florida | 5,000 | 981 (19.6) | 0.85 (0.83–0.86) | 74.5 (71.8–77.1) | 78.3 (77.0–79.5) |
| MCHS | 3,075 | 1,203 (39.1) | 0.83 (0.82–0.85) | 77.7 (75.4–80.1) | 72.1 (70.0–74.1) |
| *Preserved LVEF with RWMA* | | | | | |
| Internal test | 106 | 55 (51.9) | 0.87 (0.80–0.93) | 87.3 (78.0–96.0) | 70.6 (58.2–82.7) |
| Arizona | 274 | 198 (72.3) | 0.86 (0.81–0.91) | 93.4 (89.9–96.8) | 56.6 (46.0–67.1) |
| Florida | 306 | 152 (49.7) | 0.86 (0.81–0.89) | 88.8 (83.2–93.5) | 58.4 (50.4–65.8) |
| MCHS | 774 | 517 (66.8) | 0.85 (0.81–0.87) | 89.2 (86.5–91.7) | 55.6 (49.4–61.6) |
| *Reduced LVEF, global hypokinesis* | | | | | |
| Internal test | 94 | 26 (27.7) | 0.89 (0.81–0.95) | 76.9 (60.0–92.6) | 85.3 (75.7–93.0) |
| Arizona | 256 | 66 (25.8) | 0.82 (0.76–0.87) | 71.2 (59.6–81.5) | 73.2 (66.7–79.2) |
| Florida | 346 | 75 (21.7) | 0.78 (0.71–0.83) | 72.0 (61.6–81.8) | 72.0 (66.5–77.1) |
| MCHS | 724 | 239 (33.0) | 0.81 (0.77–0.84) | 75.7 (70.5–81.1) | 69.1 (65.1–73.2) |
| *Reduced LVEF with RWMA* | | | | | |
| Internal test | 153 | 86 (56.2) | 0.89 (0.84–0.94) | 97.7 (94.2–100.0) | 43.3 (31.5–55.4) |
| Arizona | 371 | 212 (57.1) | 0.87 (0.84–0.91) | 92.9 (89.2–96.2) | 62.9 (55.4–70.0) |
| Florida | 384 | 190 (49.5) | 0.88 (0.85–0.92) | 91.1 (87.1–94.9) | 59.8 (52.6–66.7) |
| MCHS | 1,132 | 696 (61.5) | 0.88 (0.86–0.90) | 91.8 (89.8–93.8) | 56.2 (51.7–60.8) |
| **Coronary reference test** | | | | | |
| *Coronary CTA* | | | | | |
| Internal test | 574 | 78 (13.6) | 0.91 (0.87–0.94) | 75.6 (65.4–84.6) | 85.9 (82.8–88.9) |
| Arizona | 915 | 64 (7.0) | 0.85 (0.80–0.90) | 70.3 (58.9–81.0) | 82.6 (80.0–85.1) |

| Subgroup and cohort | Studies | Obstructive CAD, n (%) | AUROC | Sensitivity, % | Specificity, % |
|---|---|---|---|---|---|
| Florida | 2,541 | 164 (6.5) | 0.86 (0.83–0.89) | 67.7 (60.3–75.0) | 85.9 (84.5–87.3) |
| MCHS | 605 | 46 (7.6) | 0.79 (0.72–0.86) | 63.0 (48.8–76.3) | 84.1 (81.2–87.1) |
| *Invasive angiography* | | | | | |
| Internal test | 749 | 324 (43.3) | 0.84 (0.81–0.87) | 83.0 (79.0–87.1) | 67.5 (63.1–72.0) |
| Arizona | 2,218 | 1,059 (47.7) | 0.84 (0.82–0.86) | 84.0 (81.8–86.2) | 66.4 (63.8–69.0) |
| Florida | 3,648 | 1,279 (35.1) | 0.82 (0.80–0.83) | 79.7 (77.6–81.9) | 67.4 (65.5–69.2) |
| MCHS | 5,209 | 2,662 (51.1) | 0.84 (0.83–0.85) | 83.8 (82.4–85.2) | 64.5 (62.6–66.3) |
| **Setting** | | | | | |
| *Outpatient* | | | | | |
| Internal test | 962 | 232 (24.1) | 0.88 (0.86–0.90) | 76.3 (70.7–81.5) | 81.6 (78.7–84.3) |
| Arizona | 1,975 | 545 (27.6) | 0.87 (0.85–0.89) | 81.3 (78.1–84.5) | 75.8 (73.5–78.0) |
| Florida | 5,014 | 964 (19.2) | 0.86 (0.84–0.87) | 77.0 (74.6–79.6) | 78.0 (76.7–79.2) |
| MCHS | 2,666 | 944 (35.4) | 0.84 (0.83–0.86) | 79.0 (76.4–81.6) | 71.3 (69.2–73.5) |
| *ED/inpatient* | | | | | |
| Internal test | 361 | 170 (47.1) | 0.86 (0.82–0.90) | 88.8 (84.0–93.4) | 61.3 (54.5–67.9) |
| Arizona | 1,158 | 578 (49.9) | 0.85 (0.83–0.87) | 85.1 (82.3–87.9) | 66.9 (62.9–70.8) |
| Florida | 1,175 | 479 (40.8) | 0.85 (0.82–0.87) | 81.2 (77.7–84.5) | 69.0 (65.4–72.4) |
| MCHS | 3,148 | 1,764 (56.0) | 0.85 (0.84–0.87) | 85.8 (84.2–87.5) | 63.9 (61.4–66.3) |
| *Outpatient, preserved LVEF, no RWMA* | | | | | |
| Internal test | 764 | 159 (20.8) | 0.87 (0.84–0.90) | 71.1 (64.0–78.0) | 83.0 (80.0–86.0) |
| Arizona | 1,620 | 384 (23.7) | 0.85 (0.83–0.87) | 77.9 (73.8–82.1) | 76.9 (74.5–79.3) |
| Florida | 4,291 | 745 (17.4) | 0.85 (0.84–0.86) | 74.1 (71.0–77.2) | 79.0 (77.7–80.3) |
| MCHS | 1,820 | 582 (32.0) | 0.83 (0.81–0.84) | 74.4 (70.8–77.9) | 73.3 (70.8–75.7) |
| **TTE to coronary reference test** | | | | | |
| *Same day or 1 day before* | | | | | |
| Internal test | 370 | 119 (32.2) | 0.90 (0.87–0.94) | 87.4 (81.1–93.4) | 75.3 (69.9–80.4) |
| Arizona | 800 | 396 (49.5) | 0.87 (0.84–0.89) | 86.6 (83.2–89.7) | 69.1 (64.6–73.6) |
| Florida | 1,187 | 353 (29.7) | 0.89 (0.87–0.91) | 82.7 (78.7–86.7) | 77.5 (74.6–80.3) |
| MCHS | 2,478 | 1,434 (57.9) | 0.86 (0.84–0.87) | 86.3 (84.6–88.1) | 63.4 (60.3–66.3) |
| *2–7 days* | | | | | |
| Internal test | 287 | 89 (31.0) | 0.88 (0.83–0.92) | 83.1 (75.2–90.6) | 75.3 (69.2–80.9) |
| Arizona | 654 | 238 (36.4) | 0.86 (0.83–0.89) | 82.8 (77.9–87.5) | 72.4 (67.9–76.7) |
| Florida | 908 | 218 (24.0) | 0.87 (0.84–0.89) | 78.0 (72.3–83.3) | 79.1 (76.1–81.9) |
| MCHS | 809 | 360 (44.5) | 0.85 (0.82–0.87) | 83.3 (79.5–87.1) | 64.4 (60.1–68.9) |
| *8–30 days* | | | | | |
| Internal test | 225 | 64 (28.4) | 0.88 (0.84–0.93) | 76.6 (66.2–86.7) | 82.6 (76.7–88.2) |
| Arizona | 662 | 186 (28.1) | 0.87 (0.84–0.90) | 83.3 (77.5–88.6) | 75.0 (71.0–78.9) |
| Florida | 1,263 | 235 (18.6) | 0.85 (0.82–0.87) | 73.6 (67.8–79.1) | 78.8 (76.2–81.3) |
| MCHS | 898 | 326 (36.3) | 0.85 (0.82–0.87) | 76.1 (71.3–80.8) | 75.5 (71.9–78.9) |
| *>30 days* | | | | | |
| Internal test | 441 | 130 (29.5) | 0.86 (0.82–0.89) | 77.7 (70.2–84.7) | 77.8 (72.8–82.5) |
| Arizona | 1,017 | 303 (29.8) | 0.86 (0.84–0.88) | 79.2 (74.4–83.6) | 74.9 (71.7–78.0) |
| Florida | 2,831 | 637 (22.5) | 0.84 (0.82–0.86) | 77.9 (74.5–81.1) | 74.5 (72.7–76.4) |
| MCHS | 1,629 | 588 (36.1) | 0.84 (0.82–0.86) | 80.6 (77.4–83.8) | 70.0 (67.1–72.9) |

**Legend.** Each subgroup heading is followed by 1 row per test cohort. AUROC (95% CI); sensitivity and specificity in % (95% CI) at the Youden J threshold. NR = not reported, fewer than 10 studies with or without obstructive CAD. Definitions are in Supplemental Methods S4. AUROC = area under the receiver operating characteristic curve; CTA = computed tomography angiography; ED = emergency department; LVEF = left ventricular ejection fraction; RWMA = regional wall motion abnormality; TTE = transthoracic echocardiography.

#### Supplemental Table S5. AI-echo and the baseline model in outpatients with a preserved LVEF and no RWMA

| Cohort and model | Studies | Obstructive CAD, n (%) | AUROC (95% CI) | P | Sensitivity, % | Specificity, % | PPV, % | NPV, % |
|---|---|---|---|---|---|---|---|---|
| **Internal test** | 762 | 159 (20.9) | | $P<0.001$ | | | | |
| AI-echo | | | 0.87 (0.84–0.90) | | 71.1 (63.8–77.9) | 82.9 (79.9–85.9) | 52.3 (45.8–59.1) | 91.6 (89.3–93.8) |
| Baseline | | | 0.74 (0.70–0.78) | | 51.6 (44.2–59.1) | 78.9 (75.7–82.1) | 39.2 (32.8–45.7) | 86.1 (83.3–88.9) |
| **Arizona** | 1,598 | 383 (24.0) | | $P<0.001$ | | | | |
| AI-echo | | | 0.85 (0.83–0.87) | | 77.8 (73.5–81.9) | 76.9 (74.4–79.3) | 51.5 (47.3–55.7) | 91.7 (90.0–93.3) |
| Baseline | | | 0.71 (0.68–0.74) | | 52.7 (47.8–57.9) | 76.1 (73.8–78.6) | 41.1 (36.7–45.6) | 83.6 (81.3–85.8) |
| **Florida** | 4,273 | 743 (17.4) | | $P<0.001$ | | | | |
| AI-echo | | | 0.85 (0.84–0.86) | | 74.2 (70.9–77.2) | 79.1 (77.7–80.4) | 42.7 (40.0–45.5) | 93.6 (92.7–94.4) |
| Baseline | | | 0.73 (0.71–0.74) | | 45.9 (42.5–49.6) | 80.8 (79.5–82.1) | 33.5 (30.6–36.5) | 87.6 (86.5–88.8) |
| **MCHS** | 1,820 | 582 (32.0) | | $P<0.001$ | | | | |
| AI-echo | | | 0.83 (0.81–0.84) | | 74.4 (70.8–77.9) | 73.3 (70.8–75.7) | 56.7 (53.3–60.2) | 85.9 (83.7–87.9) |
| Baseline | | | 0.70 (0.68–0.73) | | 65.1 (61.3–68.9) | 63.3 (60.5–65.9) | 45.5 (42.2–48.9) | 79.4 (76.8–81.8) |

**Legend.** Outpatients with a preserved LVEF (>50%) and no RWMA, in the studies with complete data for the baseline model. AUROC (95% CI); sensitivity, specificity, and predictive values in % (95% CI) at the Youden J threshold of each model, selected in the development cohort (AI-echo 0.28; baseline model 0.31). P: paired DeLong test of the 2 AUROCs, two-sided. 95% CIs: 2,000 patient-clustered bootstrap resamples. AUROC = area under the receiver operating characteristic curve; LVEF = left ventricular ejection fraction; NPV = negative predictive value; PPV = positive predictive value; RWMA = regional wall motion abnormality.

#### Supplemental Table S6. AI-echo discrimination by care setting and interval from TTE to the coronary reference test

| Cohort and setting | Same day or 1 day before | 2–7 days | 8–30 days | >30 days |
| --- | --- | --- | --- | --- |
| **Internal test** | | | | |
| Outpatient | 0.88 (0.79–0.95); 174 (11%) | 0.88 (0.82–0.93); 199 (26%) | 0.90 (0.85–0.94); 197 (25%) | 0.86 (0.82–0.90); 392 (29%) |
| ED/inpatient | 0.86 (0.81–0.91); 196 (51%) | 0.88 (0.78–0.95); 88 (43%) | 0.78 (0.60–0.94); 28 (54%) | 0.85 (0.73–0.95); 49 (35%) |
| **Arizona** | | | | |
| Outpatient | 0.92 (0.88–0.96); 125 (30%) | 0.87 (0.81–0.91); 279 (25%) | 0.86 (0.83–0.89); 607 (26%) | 0.87 (0.84–0.89); 964 (29%) |
| ED/inpatient | 0.86 (0.83–0.88); 675 (53%) | 0.84 (0.80–0.88); 375 (45%) | 0.95 (0.88–0.99); 55 (47%) | 0.75 (0.61–0.87); 53 (49%) |
| **Florida** | | | | |
| Outpatient | 0.87 (0.82–0.91); 545 (12%) | 0.85 (0.80–0.89); 604 (18%) | 0.86 (0.83–0.89); 1,164 (18%) | 0.85 (0.83–0.87); 2,701 (22%) |
| ED/inpatient | 0.87 (0.84–0.90); 642 (45%) | 0.88 (0.83–0.91); 304 (36%) | 0.73 (0.59–0.85); 99 (29%) | 0.71 (0.61–0.80); 130 (39%) |
| **MCHS** | | | | |
| Outpatient | 0.86 (0.80–0.92); 142 (51%) | 0.87 (0.83–0.91); 251 (42%) | 0.84 (0.81–0.87); 809 (34%) | 0.83 (0.81–0.85); 1,464 (33%) |
| ED/inpatient | 0.86 (0.84–0.87); 2,336 (58%) | 0.83 (0.80–0.86); 558 (46%) | 0.88 (0.81–0.95); 89 (53%) | 0.88 (0.82–0.93); 165 (61%) |

**Legend.** Each cell: AUROC (95% CI); number of studies (prevalence of obstructive CAD). Care setting of the coronary reference test. Interval: days from the TTE to the coronary reference test. Sites are not pooled. ED = emergency department; TTE = transthoracic echocardiography.

### Supplemental Table S7. AI-echo performance in demographic and risk factor subgroups

| Subgroup and cohort | Studies | Obstructive CAD, n (%) | AUROC | Sensitivity, % | Specificity, % |
| --- | --- | --- | --- | --- | --- |
| **Age** | | | | | |
| *<65 years* | | | | | |
| Internal test | 558 | 104 (18.6) | 0.90 (0.86–0.93) | 74.0 (65.0–82.0) | 88.1 (85.1–91.0) |
| Arizona | 1,205 | 341 (28.3) | 0.90 (0.88–0.92) | 77.4 (73.1–81.7) | 85.6 (83.3–87.9) |
| Florida | 3,125 | 509 (16.3) | 0.87 (0.86–0.89) | 72.3 (68.4–76.1) | 85.0 (83.6–86.4) |
| MCHS | 2,174 | 785 (36.1) | 0.88 (0.86–0.89) | 75.8 (72.8–78.8) | 82.2 (80.2–84.2) |
| *≥65 years* | | | | | |
| Internal test | 760 | 295 (38.8) | 0.85 (0.82–0.88) | 84.4 (80.1–88.5) | 67.1 (63.0–71.2) |
| Arizona | 1,925 | 779 (40.5) | 0.84 (0.82–0.86) | 85.8 (83.3–88.0) | 63.9 (61.2–66.6) |
| Florida | 3,016 | 925 (30.7) | 0.82 (0.81–0.84) | 81.6 (79.0–84.0) | 65.9 (63.8–68.0) |
| MCHS | 3,614 | 1,903 (52.7) | 0.83 (0.82–0.84) | 86.6 (85.1–88.1) | 56.3 (53.9–58.7) |
| **Sex** | | | | | |
| *Female* | | | | | |
| Internal test | 553 | 104 (18.8) | 0.89 (0.86–0.92) | 76.0 (67.6–83.8) | 85.1 (81.8–88.3) |
| Arizona | 1,142 | 243 (21.3) | 0.86 (0.83–0.88) | 71.2 (65.5–76.7) | 82.3 (79.9–84.8) |
| Florida | 2,694 | 370 (13.7) | 0.87 (0.85–0.89) | 67.8 (63.0–72.6) | 86.3 (84.9–87.7) |
| MCHS | 2,377 | 876 (36.9) | 0.84 (0.82–0.85) | 74.0 (71.0–76.9) | 74.9 (72.6–77.2) |
| *Male* | | | | | |
| Internal test | 765 | 295 (38.6) | 0.86 (0.83–0.89) | 83.7 (79.2–87.7) | 70.2 (65.9–74.4) |
| Arizona | 1,988 | 877 (44.1) | 0.86 (0.84–0.87) | 86.5 (84.2–88.7) | 65.9 (63.1–68.7) |
| Florida | 3,447 | 1,064 (30.9) | 0.83 (0.82–0.84) | 82.0 (79.7–84.2) | 67.0 (65.1–68.9) |
| MCHS | 3,411 | 1,812 (53.1) | 0.85 (0.84–0.87) | 88.0 (86.5–89.5) | 61.4 (58.9–63.8) |
| **Smoking** | | | | | |
| *Never smoker* | | | | | |
| Internal test | 728 | 170 (23.4) | 0.87 (0.84–0.90) | 74.7 (68.1–81.3) | 81.0 (77.9–84.2) |
| Arizona | 1,813 | 602 (33.2) | 0.87 (0.85–0.89) | 80.2 (77.2–83.2) | 77.2 (74.9–79.5) |
| Florida | 3,399 | 704 (20.7) | 0.86 (0.85–0.87) | 74.7 (71.4–77.9) | 80.9 (79.4–82.4) |
| MCHS | 2,417 | 1,039 (43.0) | 0.85 (0.84–0.87) | 78.2 (75.7–80.8) | 72.9 (70.6–75.1) |
| *Ever smoker* | | | | | |
| Internal test | 588 | 229 (38.9) | 0.88 (0.85–0.91) | 86.9 (82.4–91.1) | 71.9 (67.1–76.5) |
| Arizona | 1,288 | 516 (40.1) | 0.86 (0.84–0.88) | 86.6 (83.7–89.6) | 66.7 (63.5–69.9) |
| Florida | 2,702 | 722 (26.7) | 0.85 (0.84–0.87) | 82.0 (79.1–84.8) | 70.6 (68.5–72.6) |
| MCHS | 3,355 | 1,644 (49.0) | 0.85 (0.84–0.87) | 86.7 (85.1–88.3) | 63.9 (61.6–66.1) |
| **Hypertension** | | | | | |
| *Hypertension* | | | | | |
| Internal test | 814 | 303 (37.2) | 0.88 (0.85–0.90) | 87.5 (83.5–91.0) | 68.1 (64.1–72.0) |
| Arizona | 1,959 | 862 (44.0) | 0.84 (0.83–0.86) | 85.2 (82.6–87.6) | 64.2 (61.4–67.0) |
| Florida | 3,637 | 1,058 (29.1) | 0.85 (0.83–0.86) | 81.8 (79.4–84.2) | 71.4 (69.6–73.2) |
| MCHS | 4,678 | 2,368 (50.6) | 0.84 (0.83–0.85) | 84.9 (83.5–86.3) | 61.8 (59.8–63.8) |
| *No hypertension* | | | | | |
| Internal test | 509 | 99 (19.4) | 0.87 (0.83–0.91) | 63.6 (54.0–72.8) | 89.0 (85.9–92.1) |

| Subgroup and cohort | Studies | Obstructive CAD, n (%) | AUROC | Sensitivity, % | Specificity, % |
| --- | --- | --- | --- | --- | --- |
| Arizona | 1,174 | 261 (22.2) | 0.88 (0.86–0.91) | 77.0 (71.6–82.0) | 84.1 (81.7–86.4) |
| Florida | 2,552 | 385 (15.1) | 0.86 (0.84–0.88) | 69.1 (64.5–73.9) | 82.8 (81.2–84.4) |
| MCHS | 1,136 | 340 (29.9) | 0.88 (0.86–0.90) | 73.5 (68.7–78.0) | 85.9 (83.4–88.2) |
| **Diabetes** | | | | | |
| *Diabetes* | | | | | |
| Internal test | 299 | 148 (49.5) | 0.86 (0.82–0.90) | 87.8 (82.5–92.9) | 60.3 (52.5–68.0) |
| Arizona | 762 | 397 (52.1) | 0.84 (0.81–0.87) | 90.9 (88.1–93.7) | 49.3 (44.2–54.5) |
| Florida | 1,682 | 571 (33.9) | 0.84 (0.82–0.86) | 85.6 (82.6–88.5) | 63.8 (60.9–66.5) |
| MCHS | 2,054 | 1,156 (56.3) | 0.85 (0.83–0.86) | 88.7 (86.8–90.4) | 55.5 (52.1–58.6) |
| *No diabetes* | | | | | |
| Internal test | 1,024 | 254 (24.8) | 0.87 (0.85–0.90) | 78.0 (72.9–82.9) | 80.8 (78.0–83.6) |
| Arizona | 2,371 | 726 (30.6) | 0.87 (0.85–0.88) | 79.1 (75.9–81.9) | 78.5 (76.7–80.5) |
| Florida | 4,507 | 872 (19.3) | 0.86 (0.84–0.87) | 73.6 (70.5–76.5) | 80.6 (79.2–81.8) |
| MCHS | 3,760 | 1,552 (41.3) | 0.85 (0.84–0.86) | 79.6 (77.5–81.5) | 73.1 (71.4–74.9) |
| **Hyperlipidemia** | | | | | |
| *Hyperlipidemia* | | | | | |
| Internal test | 798 | 306 (38.3) | 0.87 (0.85–0.89) | 85.9 (81.8–89.5) | 69.3 (65.3–73.1) |
| Arizona | 1,875 | 825 (44.0) | 0.84 (0.83–0.86) | 84.4 (81.9–86.9) | 64.3 (61.5–67.2) |
| Florida | 3,335 | 977 (29.3) | 0.85 (0.83–0.86) | 81.2 (78.5–83.6) | 71.9 (70.0–73.7) |
| MCHS | 4,647 | 2,388 (51.4) | 0.84 (0.83–0.85) | 85.1 (83.7–86.6) | 61.2 (59.2–63.1) |
| *No hyperlipidemia* | | | | | |
| Internal test | 525 | 96 (18.3) | 0.87 (0.82–0.90) | 67.7 (58.1–76.9) | 86.7 (83.4–89.8) |
| Arizona | 1,258 | 298 (23.7) | 0.89 (0.87–0.91) | 80.2 (75.6–84.7) | 83.0 (80.7–85.4) |
| Florida | 2,854 | 466 (16.3) | 0.86 (0.84–0.87) | 72.5 (68.4–76.5) | 81.3 (79.8–82.9) |
| MCHS | 1,167 | 320 (27.4) | 0.87 (0.85–0.90) | 70.9 (65.7–76.0) | 86.1 (83.7–88.4) |

**Legend.** Values as in Supplemental Table S4. Age at the TTE. Ever smoker: former or current. A risk factor was present when a diagnosis code was recorded on or before the date of the TTE. A study with a missing value is in neither group. NR = not reported, fewer than 10 studies with or without obstructive CAD.

### SUPPLEMENTAL FIGURES

**Supplemental Figure S1. Study flow.** Number of studies at each step, from the 3 sources to the development and test cohorts. A source count is the number of TTE–test pairs that met the pairing, exclusion, and reference-standard rules (earlier screening steps are not shown): invasive angiography at the 4 sites, CT at Rochester, and CT at Arizona, Florida, and MCHS. Studies at other sites of Rochester patients were removed. Limited TTE studies were excluded from the test cohorts only. Other studies of the same patient: the studies other than the 1 kept study of each patient.

**Supplemental Figure S2. Calibration.** Observed frequency of obstructive CAD vs the mean AI-echo score in 10 equal-frequency bins in **(A)** the internal test cohort, **(B)** Arizona, **(C)** Florida, and **(D)** MCHS, with the Brier score and the adaptive calibration error (ACE), each with its 95% CI. The dotted line is perfect calibration.

**Supplemental Figure S3. AI-echo and the baseline model in outpatients with a preserved LVEF and no RWMA.** Receiver operating characteristic curves of the AI-echo model (solid) and the baseline model (dashed) in **(A)** the internal test cohort, **(B)** Arizona, **(C)** Florida, and **(D)** MCHS, in the outpatients with a preserved LVEF (>50%), no RWMA, and complete data for the baseline model. The circles mark the Youden J threshold of each model, selected in the development cohort. Each panel gives the AUROC (95% CI) of both models, the difference (AI-echo minus baseline model) with its 95% CI (patient-clustered bootstrap), and its P value (paired DeLong test, two-sided). Supplemental Table S5 gives the operating characteristics.

### Supplemental Figure S1. Study flow.

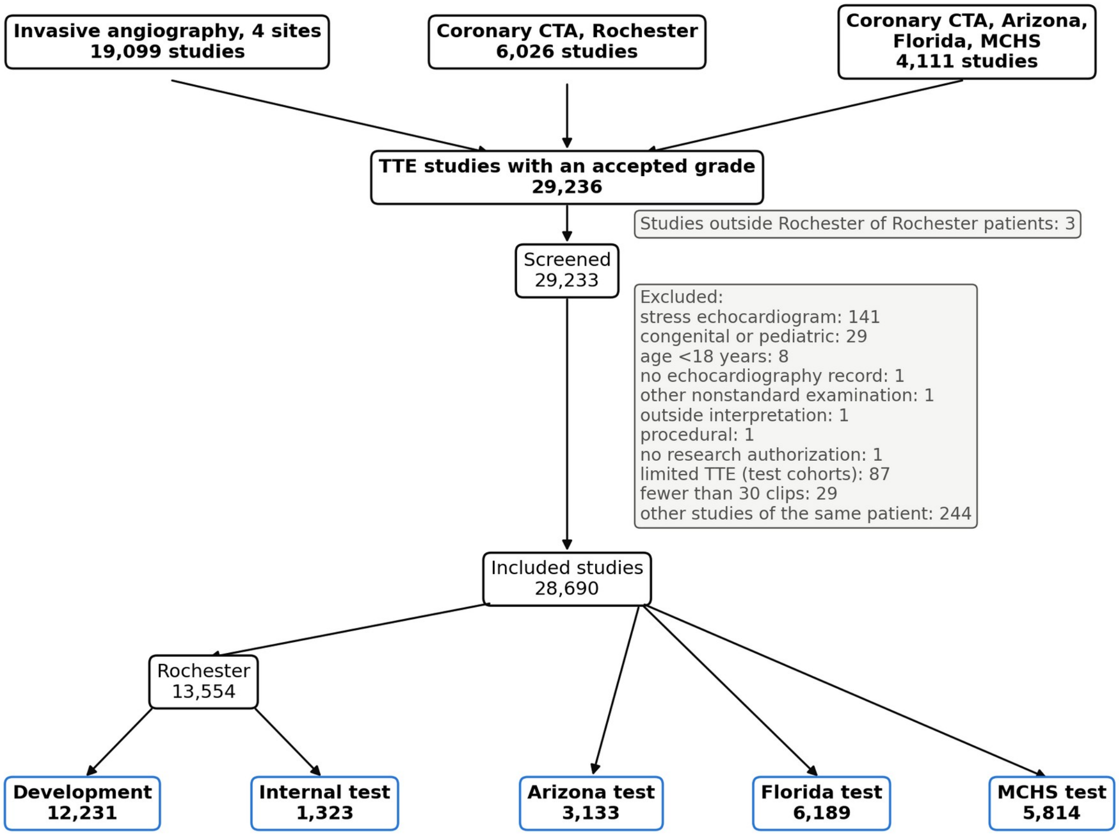

### Supplemental Figure S2. Calibration.

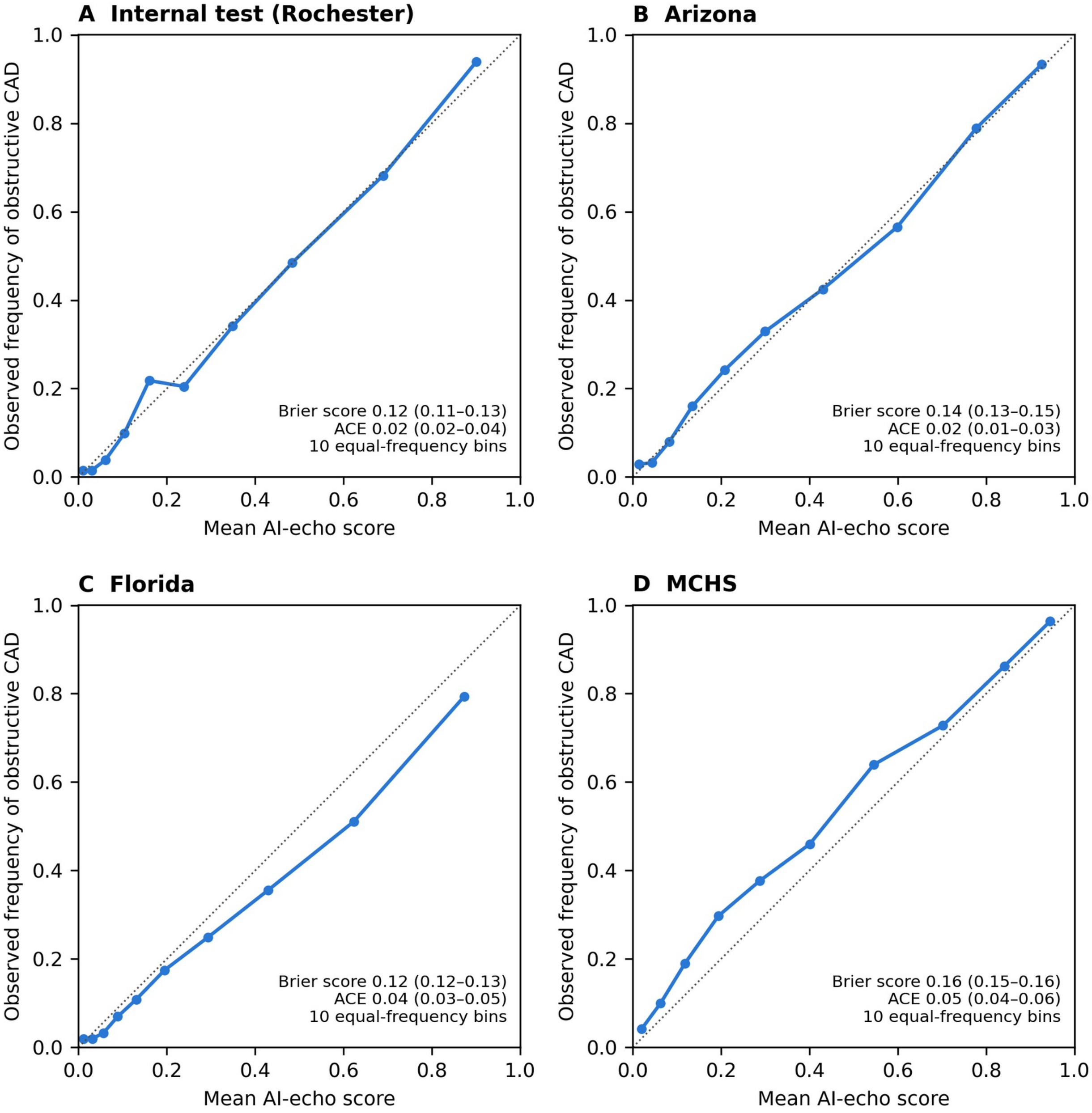

### Supplemental Figure S3. AI-echo and the baseline model in outpatients with a preserved LVEF and no RWMA.

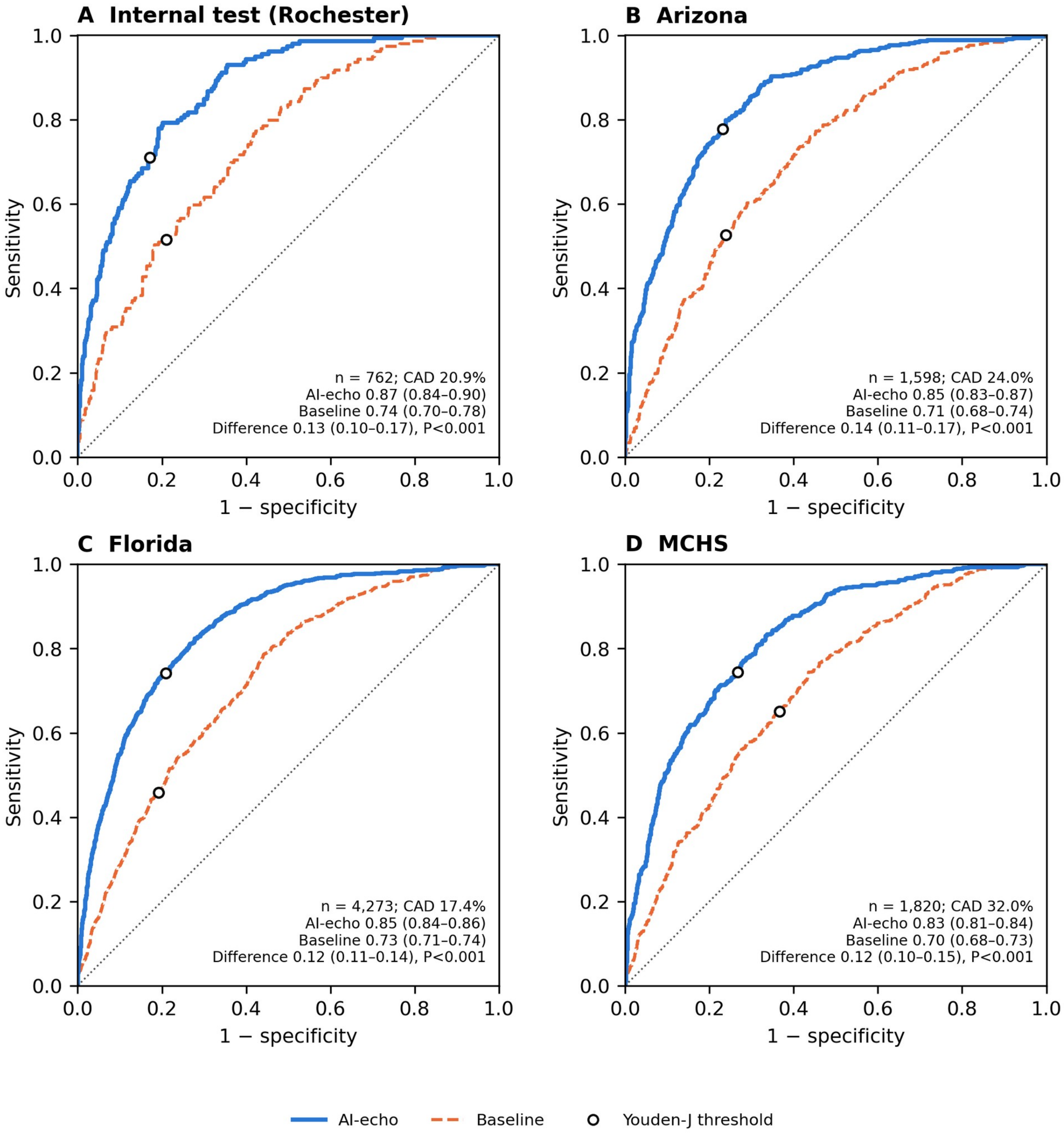
